# Conservation-constrained spatial routing of genetic signals to trait-relevant cells

**DOI:** 10.64898/2026.12.21.26371183

**Authors:** Bo Yang, Sa Song, Wenrui He, Shuyu Esther Zhang, Meng Shi, Kun Tang, Jing Tian

**Affiliations:** Center for Automated and Innovative Drug Discovery, College of Life Sciences, Northwest University, Xi’an, China; Key Laboratory of Resource Biology and Biotechnology in Western China, Ministry of Education, School of Medicine, Northwest University, Xi’an, China; Faculty of Science, School of Medical Science, the University of Sydney, Sydney, Australia; Wenzhou Medical University, Wenzhou, China

**Keywords:** Genome-wide association studies, Spatial transcriptomics, Conservation-constrained spatial routing, Statistical fine-mapping, Cell-type-specific gene prioritization, Psychiatric disorders

## Abstract

Spatial mapping of genome-wide association studies (GWAS) can identify trait-relevant cells, but tracing individual genetic signals to these cells remains difficult. Here we introduce Locus-to-cell Conservation-constrained Spatial Routing (LCSR), which allocates evidence from fine-mapped signals across variants, genes and spatial locations while conserving each signal’s total evidence and tracking individual routes. In a benchmark of 77 human traits mapped to a mouse embryonic section, mean recovery of predefined core positive tissues across 58 evaluable traits was 35.3-39.4% for LCSR versus 19.8% for gsMap at comparable reference-based false-positive rates. Across all 77 traits, mean graded recall was 16.1% for LCSR-SGK and 21.5% for LCSR-GSS versus 13.6% for gsMap at a relevance weight of 0.50, with improvements consistent across weights of 0.25-0.75. Removing both conservation constraints reduced allocation to core positive tissues overall. Across 195 brain sections from two mice, LCSR identified recurrent neuronal enrichment for major depressive disorder and schizophrenia and astrocytic and cerebellar molecular layer enrichment for suicide attempt. Human cell-type-specific Mendelian randomization and colocalization supported prioritizing *SDK1* in excitatory neurons for depressive, *DPYD* in oligodendrocytes for schizophrenia and *FURIN* in excitatory neurons for suicide attempt. LCSR connects the genetic architecture of complex traits with their spatial and cellular organization, enabling locus-level interpretation and cell-informed gene prioritization.

## Introduction

Genome-wide association studies (GWAS) have identified thousands of loci associated with human complex traits and diseases^1,2^. Translating these associations into biological mechanisms remains a major challenge^3^. Most trait-associated variants reside in noncoding regions, where linkage disequilibrium (LD) complicates the identification of causal variants and their regulatory target genes^4,5^. Moreover, the regulatory effects of genetic variants can differ across cell types, making the identification of relevant cell populations essential to understanding how genetic variation contributes to complex traits^6,7^. Single-cell RNA sequencing (scRNA-seq) characterizes gene expression across heterogeneous cell populations, whereas spatial transcriptomics (ST) preserves information about the anatomical organization of these populations^8,9^. Integrating GWAS with these transcriptomic data offers an opportunity to investigate the cellular and spatial basis of complex trait associations^10^.

Several computational methods have been developed to integrate GWAS with transcriptomic data. Early approaches, including RolyPoly, LDSC-SEG and MAGMA-based cell-type analyses, associated genetic variation with cell-type-specific gene expression^11–13^. Subsequent methods, such as CELLECT, sc-linker and EPIC, incorporated measures of cell-type specificity, functional annotations and statistical modelling to identify trait-relevant cell populations^14–16^. More recently, scDRS and scPagwas have enabled the assessment of genetic associations at single-cell resolution and across cellular programs^17,18^. The emergence of spatial transcriptomics has further extended these analyses to the anatomical organization of trait-associated cells. gsMap identifies trait-associated cells within their native tissue locations^19^, whereas Spacelink and EdgeMap associate genetic variation with spatially variable gene programs and spatially organized cell-cell communication^20,21^.

Despite these advances, determining how individual genetic signals contribute to spatial associations remains challenging. A GWAS locus may contain multiple correlated variants, each potentially linked to several target genes that are expressed across distinct cell populations and anatomical regions^3,5,7^. Although enrichment and gene-scoring approaches can identify trait-relevant tissues and cells, they generally do not explicitly account for how the evidence from an individual genetic signal is distributed among alternative variant-gene-space mappings^11,12,17,19^. Similar spatial enrichment patterns may therefore arise from different sets of genetic signals, whereas a single signal may contribute to multiple spatially distinct cell populations. Furthermore, differences in the number of candidate genes, gene expression profiles and spatial annotation sizes can influence the relative contributions of individual mappings^22^. Resolving these contributions requires an allocation strategy that preserves the genetic evidence assigned to each signal while retaining its distribution across candidate genes and spatial locations.

Here we developed Locus-to-cell Conservation-constrained Spatial Routing (LCSR), a method that traces genetic association signals through variants and candidate genes to spatially annotated cell populations. LCSR uses LD-aware statistical fine-mapping to identify distinct association signals and estimate signal-specific variant weights^23^, integrates genomic proximity and regulatory annotations to assign variant-to-gene weights^6,24^, and distributes gene-level evidence across spatial locations. For spatial allocation, LCSR uses either gene spatial specificity (GSS) scores from gsMap^19^ or a soft multi-scale spatial gene kernel (SGK) that incorporates spatial proximity and transcriptional similarity across neighborhood scales. Conditional normalization at successive mapping stages conserves the total evidence assigned to each genetic signal and enables its decomposition into individual signal-variant-gene-space contributions. Spatial enrichment is assessed against an empirical null generated by matched LD-block resampling while preserving the original signal-level evidence masses.

We evaluated LCSR using an external CRISPR perturbation benchmark, simulations with prespecified variant-gene-tissue relationships and conservation ablation analyses. Across 77 complex traits, LCSR showed improved recovery of predefined trait-relevant tissues relative to gsMap at comparable reference-based false-positive rates. Application to psychiatric and neurobehavioral traits across whole-brain spatial transcriptomic data further enabled the prioritization of candidate gene-cell pairs, supported by human brain cell-type-specific Mendelian randomization and colocalization analyses. Together, these analyses demonstrate the utility of LCSR for tracing the genetic origins of spatial associations and prioritizing candidate genes for cell-type-informed functional investigation.

## Results

### Overview of LCSR

LCSR integrates GWAS summary statistics with an LD reference panel, genomic and regulatory annotations, and spatial transcriptomic data comprising expression profiles, spatial coordinates and biological annotations. GWAS variants are assigned to predefined LD blocks, and blocks containing at least one genome-wide significant single-nucleotide polymorphism (SNP, *P* < 5 × 10⁻⁸) are fine-mapped using SuSiE-RSS^23^. Each resolved signal is assigned an evidence mass (Hₛ), defined as the squared GWAS Z-score of its anchor SNP, together with signal-specific posterior weights across SNPs (Fig. 1a). These posterior weights are combined with normalized SNP-to-gene weights derived from proximity to transcription start sites (TSSs) and activity-by-contact (ABC) regulatory annotations^24^ (Fig. 1b). The resulting gene-level evidence is allocated across spatial observations using either SGK, which integrates spatial proximity and transcriptional similarity across neighbourhood scales, or GSS scores from gsMap^19^. Gene-wise normalization of spatial weights preserves the evidence assigned to each gene and, together with SNP-to-gene normalization, conserves the total evidence of each signal throughout the mapping process. Aggregating these allocations within biological annotations yields annotation-level evidence while retaining individual signal-SNP-gene-annotation contributions (Fig. 1c). To assess spatial enrichment, LCSR constructs an empirical null distribution by sampling pseudo-causal SNPs from matched LD blocks and assigning them the original signal masses. Enrichment is quantified as the ratio of observed to expected evidence mass, with statistical significance assessed using empirical *P* values and false discovery rate (FDR) correction (Fig. 1d). Details of the GWAS and spatial transcriptomic datasets are provided in Supplementary Tables S1 and S2.

**Fig. 1.**
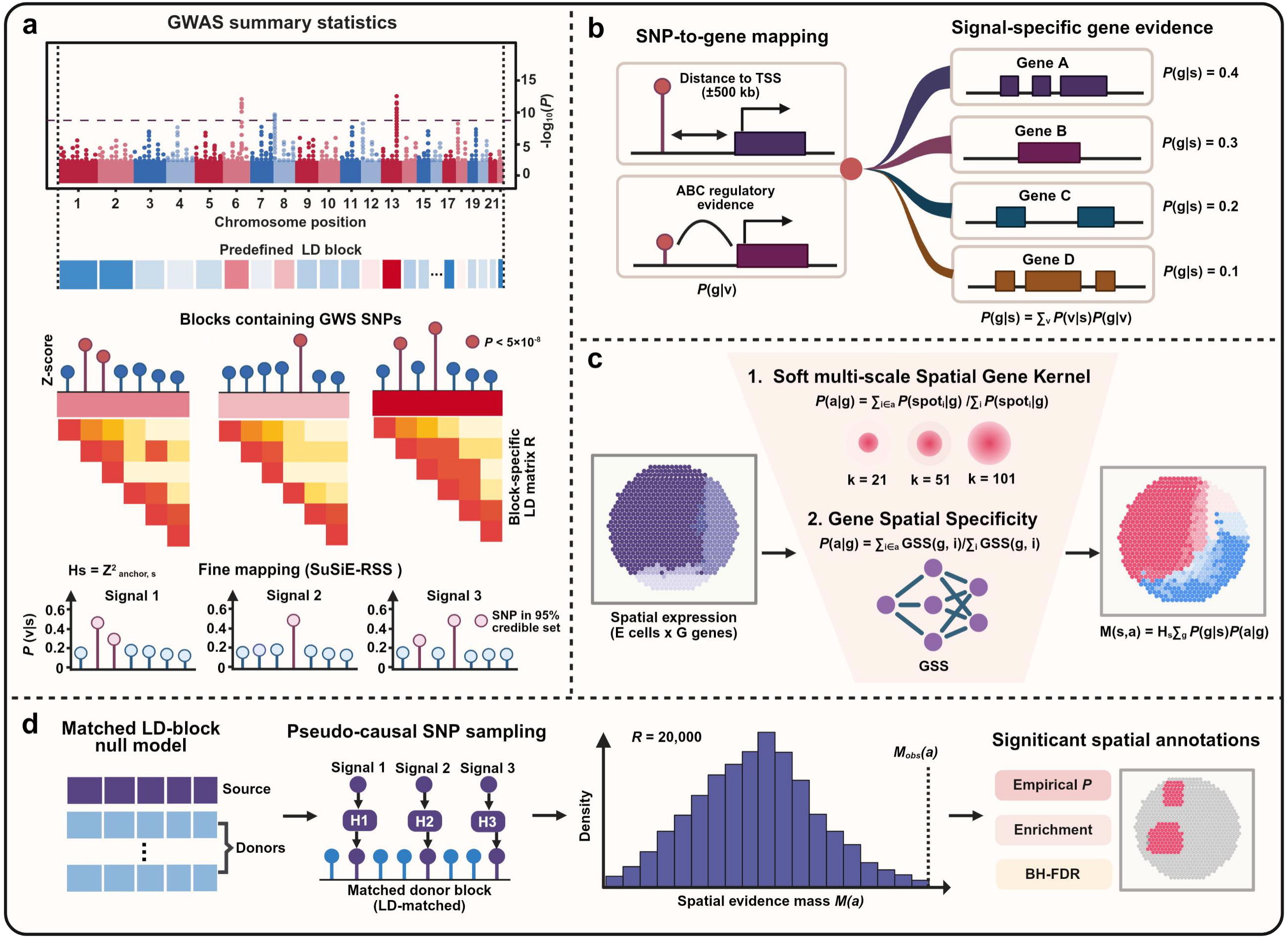
LCSR workflow for tracing GWAS evidence to spatial annotations. **a,** GWAS variants are assigned to predefined LD blocks. Blocks containing at least one genome-wide significant (GWS) SNP (red circles; *P* < 5 × 10⁻⁸) are fine-mapped using SuSiE-RSS. Each resolved signal is assigned an evidence mass equal to the squared Z-score of its anchor SNP and posterior weights over retained SNPs. SNPs in the 95% credible sets are also indicated. **b,** Candidate genes are weighted using proximity to the transcription start site (TSS) and activity-by-contact (ABC) regulatory evidence. These weights are combined with signal-specific SNP posterior weights to determine the evidence allocated to each gene. **c,** SGK or GSS distributes each gene’s evidence across spatial observations; summing observation-level allocations within biological annotations yields the signal’s annotation-level evidence. **d,** In each of 20,000 replicates, LCSR samples pseudo-causal SNPs from matched donor LD blocks and assigns them the original signal masses. The resulting null distribution is used to calculate empirical *P* values, observed-to-expected (O/E) enrichment and false discovery rate (FDR)-adjusted *P* values using the Benjamini-Hochberg procedure. Created with BioRender.com (https://www.biorender.com/). LCSR, Locus-to-cell Conservation-constrained Spatial Routing; ABC, activity-by-contact; GWS, genome-wide significant; SGK, soft multi-scale spatial gene kernel; GSS, gene spatial specificity.

### Regulatory annotations improve SNP-to-gene prioritization

To evaluate the contribution of regulatory annotations to SNP-to-gene prioritization, we compared different feature combinations using an external CRISPR benchmark comprising 3,716 regulatory element-gene pairs (201 regulated and 3,515 unregulated pairs; Extended Data Fig. 1a,b and Supplementary Tables S3 and S4). Distance alone yielded an area under the receiver operating characteristic curve (AUROC) of 0.835 and an area under the precision-recall curve (AUPRC) of 0.279. Incorporating activity-by-contact (ABC) information increased the AUROC to 0.840 and the AUPRC to 0.294. Further inclusion of GeneHancer annotations increased these values to 0.846 and 0.331, respectively. Whereas adding chromatin contact scores yielded no further improvement at the reported precision (Supplementary Table S3). These results indicate improved ranking of experimentally supported regulatory element-gene pairs rather than calibration of causal gene probabilities.

GeneHancer supported 81 of the 201 regulated pairs (40.3%) and 167 of the 3,515 unregulated pairs (4.8%), covering 248 of the 3,716 benchmark pairs (6.7%, Extended Data Fig. 1c). Despite the improvement in benchmark performance, GeneHancer covered only 2.8% of SNP-gene pairs in the genome-wide distance-plus-ABC mapping and altered the top-ranked candidate gene for 2.3% of the SNPs evaluated (Extended Data Fig. 1d, e and Supplementary Table S5). Given the limited genome-wide coverage of GeneHancer, we retained the distance-plus-ABC model for the primary LCSR analyses and evaluated GeneHancer-augmented models separately.

### LCSR prioritizes trait-relevant tissues during embryonic development

To assess the spatial distribution of trait-associated genetic evidence, we applied LCSR to GWAS summary statistics for intelligence quotient (IQ), mean corpuscular haemoglobin concentration (MCHC) and height using an E16.5 Stereo-seq section from the mouse organogenesis atlas^25^. Among the 25 tissue annotations, IQ-associated evidence was concentrated in the developing nervous system, MCHC-associated evidence was enriched in the liver, and height-associated evidence was distributed across developing skeletal and connective-tissue compartments (Fig. 2a, Extended Data Fig. 2 and Supplementary Table S6).

**Fig. 2.**
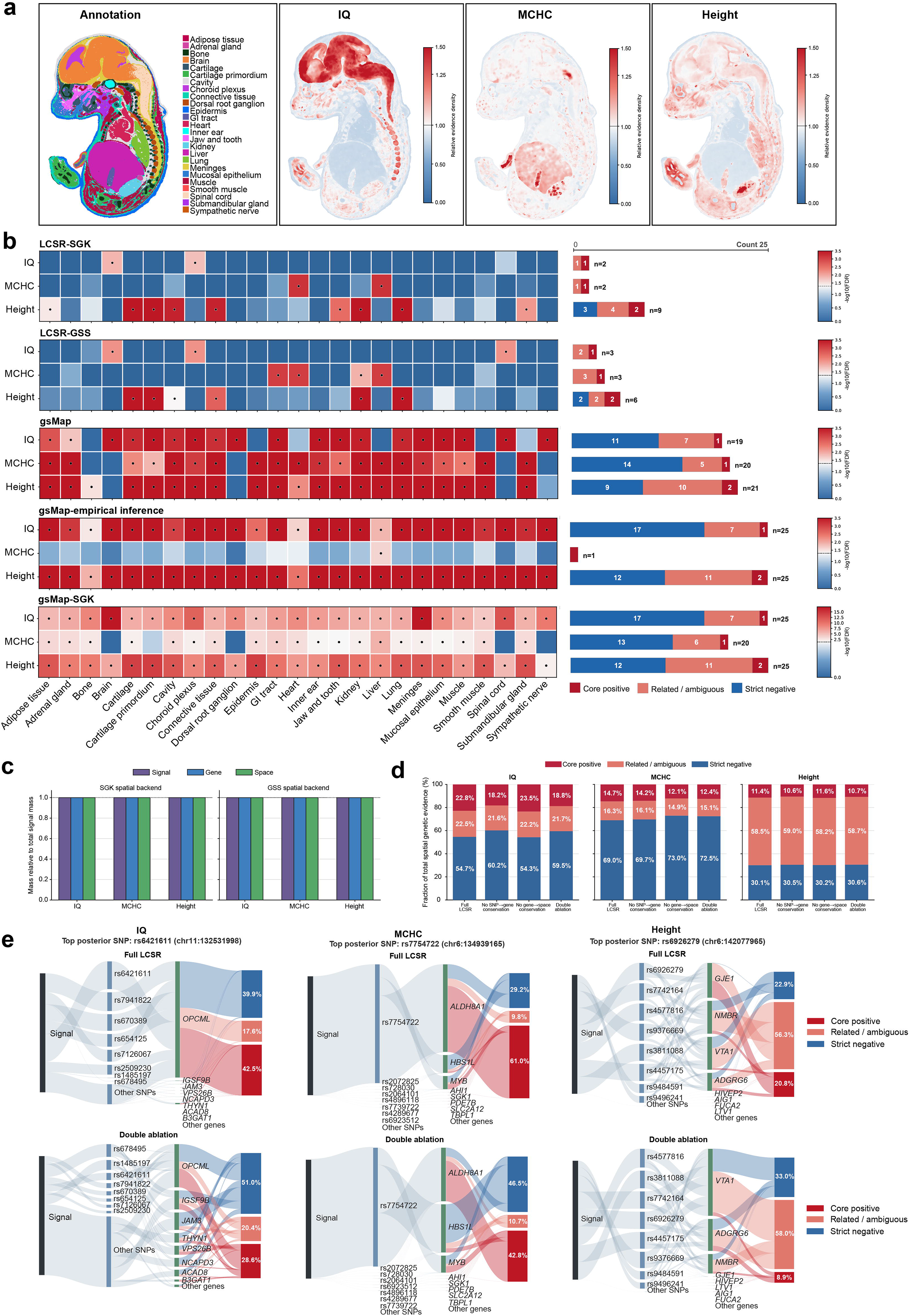
Spatial allocation and conservation of genetic evidence for IQ, MCHC and height. **a,** Tissue annotations and LCSR-SGK relative evidence density maps for IQ, MCHC and height in the E16.5_E1S1 Stereo-seq section. A value of 1 indicates uniform allocation across observations within the section. **b,** Tissue associations across 25 annotations for LCSR-SGK, LCSR-GSS, native gsMap, gsMap-front with LCSR empirical inference and gsMap-SGK. Heatmap colours represent −log₁₀(FDR); black dots indicate FDR < 0.05 for each configuration. Stacked bars show the numbers of significant calls in the predefined core-positive (red), related/ambiguous (salmon) and strict-negative (blue) tissue classes; *n* denotes the total number of calls. **c,** Signal-, gene- and spatial-level evidence masses, each normalized by the total input signal mass, for IQ (182 signals), MCHC (348 signals) and height (4,677 signals), shown for SGK and GSS. **d,** Proportion of evidence allocated to each tissue class under full LCSR and three ablations removing SNP-to-gene normalization, gene-to-space normalization or both. Each model’s total spatial mass is used as the denominator. **e,** Signal-SNP-gene-tissue-class flows for representative signals under full LCSR (top) and double ablation (bottom). Labels identify the highest-posterior SNP and its GRCh38 position. Link widths and terminal percentages are expressed relative to the spatial mass of the corresponding signal under each model. Remaining SNPs and genes are grouped as “Other SNPs” and “Other genes”. Panels d and e use GSS and the same input signals, signal masses and candidate mapping graph. IQ, intelligence quotient; MCHC, mean corpuscular haemoglobin concentration; SGK, soft multi-scale spatial gene kernel; GSS, gene spatial specificity.

To assess tissue prioritization, we classified the tissue annotations for each trait into predefined core positive, related/ambiguous and strict negative categories (Supplementary Table S7). At their respective significance thresholds, all five configurations identified one core positive tissue for IQ, one for MCHC and two for height. For IQ, MCHC and height, respectively, the numbers of significant strict negative tissues were 0, 0 and 3 for LCSR-SGK; 0, 0 and 2 for LCSR-GSS; 11, 14 and 9 for native gsMap; 17, 0 and 12 for gsMap with LCSR empirical inference; and 17, 13 and 12 for gsMap-SGK (Fig. 2b and Supplementary Table S8). Although replacing native gsMap inference with LCSR empirical inference eliminated strict negative calls for MCHC, neither modifying the inference procedure nor introducing SGK alone consistently reduced strict negative calls across traits. These results show that full LCSR recovered predefined core positive tissues with relatively few strict negative calls. Because these comparisons were based on method-specific significance thresholds, we subsequently evaluated tissue recovery at matched reference-based false-positive rates.

### LCSR conserves genetic evidence across mapping layers

To assess evidence conservation across mapping layers, we first examined a representative genetic signal with an input evidence mass of 344.36. Both LCSR-GSS and LCSR-SGK preserved the total input mass during allocation across SNPs, candidate genes and the 25 tissue annotations (Extended Data Fig. 3 and Supplementary Table S9). Although the two spatial backends produced different tissue-level distributions, both conserved the total evidence mass and retained the quantitative contribution of each signal-SNP-gene-tissue route.

We then assessed evidence conservation across all resolved signals for IQ, MCHC and height. The three analyses comprised 182, 348 and 4,677 genetic signals, mapping to 4,236, 6,714 and 15,231 genes, with total input evidence masses of 7,542.33, 38,138.74 and 652,536.07, respectively (Fig. 2c and Supplementary Table S10). For both LCSR-GSS and LCSR-SGK, the total evidence masses were conserved across mapping layers, with maximum relative discrepancies of 9.65 × 10⁻¹⁶ for signal-to-gene mapping and 3.21 × 10⁻¹⁵ for gene-to-tissue mapping. These results confirm numerical conservation of genetic evidence throughout the mapping process, irrespective of the spatial allocation backend used.

### Conservation constraints improve the specificity of genetic evidence allocation

To determine how conservation constraints affect tissue-level evidence allocation, we systematically removed normalization at the SNP-to-gene and gene-to-space mapping stages of LCSR-GSS while retaining the original genetic signals, input evidence masses and candidate mapping graph. In the full model, core positive tissues accounted for 22.8%, 14.7% and 11.4% of the total spatial evidence for IQ, MCHC and height, respectively. Removing both constraints reduced these proportions to 18.8%, 12.4% and 10.7%, respectively (Fig. 2d and Supplementary Tables S11 and S12). Conversely, the proportion of evidence allocated to strict negative tissues increased from 54.7% to 59.5% for IQ and from 69.0% to 72.5% for MCHC. Removing either constraint individually produced trait-dependent changes, and the effects of the two constraints were not strictly additive. Because removing normalization can alter the total evidence mass, comparisons were based on the proportion of evidence allocated to each tissue category. Decomposition of individual genetic signals into SNP-gene-tissue routes further illustrated how removing conservation constraints redistributed evidence among alternative mapping routes (Fig. 2e and Supplementary Table S13).

To further examine the effect of normalization under known causal relationships, we simulated prespecified causal SNP-gene-tissue routes across 30 independent LD blocks and compared gene-wise normalization with global-only normalization under gene abundance perturbation while maintaining the same total evidence mass. For an illustrative signal with an input mass of 260.80, the proportion of evidence assigned to the prespecified causal SNP-gene-tissue route was 3.60% under gene-wise normalization with abundance perturbation, compared with 5.03% under global-only normalization without perturbation and 0.37% under global-only normalization with perturbation (Extended Data Fig. 4a and Supplementary Table S14). Across the 30 independent LD blocks, recovery of prespecified gene-tissue pairs also varied across normalization and perturbation conditions, with mean block-level recovery rates of 23.3%, 16.7% and 7.5% under the three respective conditions (Extended Data Fig. 4b and Supplementary Table S15). Together, these results show that local normalization can limit the redistribution of genetic evidence driven by differences in gene abundance, although causal route recovery remains dependent on the underlying genetic mapping weights and spatial expression profiles.

### LCSR improves tissue prioritization at matched false-positive rates

To systematically evaluate tissue prioritization, we compared LCSR-SGK, LCSR-GSS and gsMap across 77 GWAS traits and 25 tissue annotations. For each held-out trait, method-specific significance thresholds were calibrated using the remaining 76 traits to target a 5% false-positive rate (FPR) among predefined strict negative tissues, excluding related/ambiguous tissues from calibration (Fig. 3a and Supplementary Tables S16-S18). The resulting macro-averaged FPRs across held-out traits were 4.92%, 4.90% and 4.54% for LCSR-SGK, LCSR-GSS and gsMap, respectively, with corresponding pooled FPRs of 5.08%, 5.08% and 5.16%. Although the overall FPRs were comparable, their distributions across traits differed. LCSR-SGK, LCSR-GSS and gsMap made no strict negative calls for 39, 37 and 63 of the 77 traits, respectively, whereas gsMap exhibited a subset of traits with high FPRs (Supplementary Table S18).

**Fig. 3.**
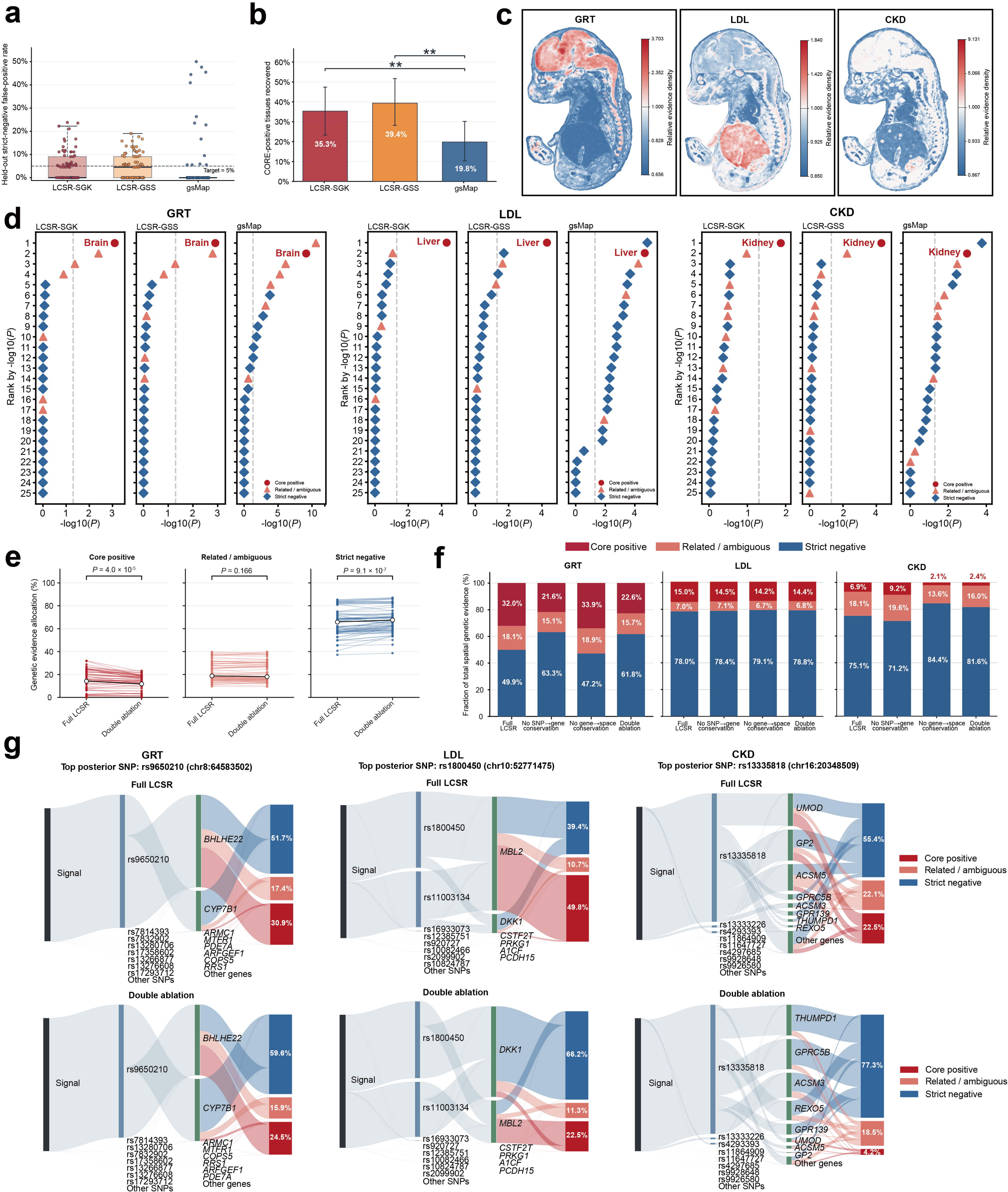
Tissue recovery at matched false-positive rates and locus-level evidence allocation across 77 GWAS. **a,** Held-out false-positive rates (FPRs) among predefined strict-negative tissues. For each method and held-out GWAS, thresholds were calibrated using the other 76 GWAS to target a 5% FPR. The dashed line marks the target. Points represent individual GWAS; boxes show the median and interquartile range, whiskers show the 5th-95th percentiles and diamonds indicate the mean. **b,** Mean per-trait recovery of core-positive tissues among the 58 GWAS with at least one such annotation (69 trait-tissue pairs). Error bars show 95% percentile bootstrap confidence intervals from 10,000 trait-level resamples. Two-sided paired Wilcoxon signed-rank tests with Holm correction across three method contrasts gave *P* = 0.0054 for LCSR-SGK versus gsMap and *P* = 0.0017 for LCSR-GSS versus gsMap; asterisks indicate *P* < 0.01. **c,** LCSR-SGK relative evidence density maps for GRT, LDL and CKD in the E16.5 mouse embryo. **d,** Tissue rankings by nominal −log₁₀(*P*) for LCSR-SGK, LCSR-GSS and gsMap. Red circles indicate core-positive tissues, salmon triangles indicate related/ambiguous tissues and blue diamonds indicate strict-negative tissues. The dashed line marks nominal *P* = 0.05. **e,** Paired tissue-class evidence shares for full LCSR and double ablation across 77 GWAS. Lines connect the same GWAS, and open circles joined by black lines indicate medians. *P* values are from two-sided paired Wilcoxon signed-rank tests with Holm correction across the three tissue classes. **f,** Tissue-class evidence shares for GRT, LDL and CKD under full LCSR and the three ablation configurations. **g,** Representative signal-SNP-gene-tissue-class flows under full LCSR (top) and double ablation (bottom). Labels show the highest-posterior SNP and its GRCh38 position. Terminal percentages refer to each model’s spatial total for that signal. GRT, general risk tolerance; LDL, low-density lipoprotein cholesterol; CKD, chronic kidney disease.

Among the 58 traits with at least one predefined core positive tissue (69 core positive trait-tissue pairs), mean per-trait recovery was 35.3% for LCSR-SGK (95% confidence interval (CI), 23.3-47.4%) and 39.4% for LCSR-GSS (95% CI, 27.3-51.7%), compared with 19.8% for gsMap (95% CI, 10.3-30.2%; Fig. 3b and Supplementary Table S19). Among the 58 traits with at least one predefined core positive tissue (69 core positive trait-tissue pairs), mean per-trait recovery was 35.3% for LCSR-SGK (95% confidence interval (CI), 23.3-47.4%) and 39.4% for LCSR-GSS (95% CI, 27.3-51.7%), compared with 19.8% for gsMap (95% CI, 10.3-30.2%; Fig. 3b and Supplementary Table S19). When all core positive trait-tissue pairs were weighted equally, LCSR-SGK, LCSR-GSS and gsMap recovered 21, 26 and 12 of the 69 pairs, respectively. Thus, both per-trait and pooled analyses showed greater recovery of predefined core positive tissues by LCSR at comparable reference-based FPRs.

To extend the evaluation to all 77 traits and account for uncertainty in tissue relevance, we assigned partial relevance weights to related/ambiguous tissues while retaining the original FPR-calibrated thresholds. At a relevance weight of 0.50, mean graded recall was 16.1% for LCSR-SGK and 21.5% for LCSR-GSS, compared with 13.6% for gsMap. This pattern was consistent across alternative relevance weights: graded recall was 19.1%, 24.6% and 15.2% at a weight of 0.25, and 14.7%, 20.0% and 12.9% at a weight of 0.75, respectively (Extended Data Fig. 5d and Supplementary Table S20). Individual trait-tissue associations are shown in Extended Data Fig. 5a-c. These results demonstrate that the improved tissue prioritization by LCSR was consistent across both spatial backends and different definitions of tissue relevance.

### Conservation constraints shape locus-level evidence allocation across tissues

To examine the spatial and anatomical contexts of genetic associations, we selected general risk tolerance (GRT), low-density lipoprotein cholesterol (LDL) and chronic kidney disease (CKD) as representative traits, for which LCSR prioritized the brain, liver and kidney, respectively (Fig. 3c,d). To assess the broader effect of conservation constraints on tissue-level evidence allocation, we compared tissue-level evidence shares between the full LCSR-GSS model and the model lacking both constraints across all 77 GWAS traits (Fig. 3e and Supplementary Tables S21 and S22). Relative to double ablation, the full model increased the proportion of evidence allocated to core positive tissues by a median of 0.294 percentage points (pp) and a mean of 1.736 pp (Holm-adjusted paired Wilcoxon *P* = 4.05 × 10^-5^). The core positive share increased in 43 traits, decreased in 15 and remained unchanged in 19. Conversely, the proportion of evidence allocated to strict negative tissues decreased by a median of 1.245 pp and a mean of 1.947 pp (Holm-adjusted *P* = 9.14 × 10^-7^), whereas the change for related/ambiguous tissues was not statistically significant (Holm-adjusted *P* = 0.166). These results indicate that conservation constraints preferentially shifted evidence towards predefined core positive tissues across traits, although the magnitude and direction of redistribution varied among individual traits.

For the three representative traits, the full model increased the core positive evidence share relative to double ablation by 9.44 pp for GRT (32.01% versus 22.58%), 0.53 pp for LDL (14.96% versus 14.44%) and 4.49 pp for CKD (6.89% versus 2.40%; Fig. 3f and Supplementary Table S22). Decomposition of individual genetic signals further revealed specific SNP-gene-tissue routes contributing to these spatial associations, including rs9650210-*BHLHE22*-brain for GRT, rs1800450-*MBL2*-liver for LDL and rs13335818-*UMOD-*kidney for CKD (Fig. 3g and Supplementary Table S23). By retaining the quantitative contributions of individual mapping routes, LCSR enables tissue-level associations to be traced back to their constituent genetic signals and candidate genes.

### LCSR resolves the spatial and cellular distribution of genetic associations for psychiatric traits

To investigate the spatial and cellular distribution of genetic associations for psychiatric and neurobehavioral traits, we applied LCSR to GWAS summary statistics for bipolar disorder (BIP), major depressive disorder (MDD), schizophrenia (SCZ), substance use disorder (SUD), anorexia nervosa (AN), post-traumatic stress disorder (PTSD), anxiety (ANX) and suicide attempt (SA), using both the developing mouse embryo and whole-brain spatial transcriptomic references (Fig. 4a,b and Supplementary Tables S24-S26). In the embryonic reference, brain enrichment was most pronounced for BIP and MDD (empirical *P* = 0.00115 and 0.00075, respectively; Supplementary Table S24), whereas the remaining traits exhibited weaker or more spatially dispersed tissue-level associations. To resolve these associations at finer anatomical and cellular resolution, we extended the analysis to a whole-mouse-brain spatial transcriptomic atlas^26^.

**Fig. 4.**
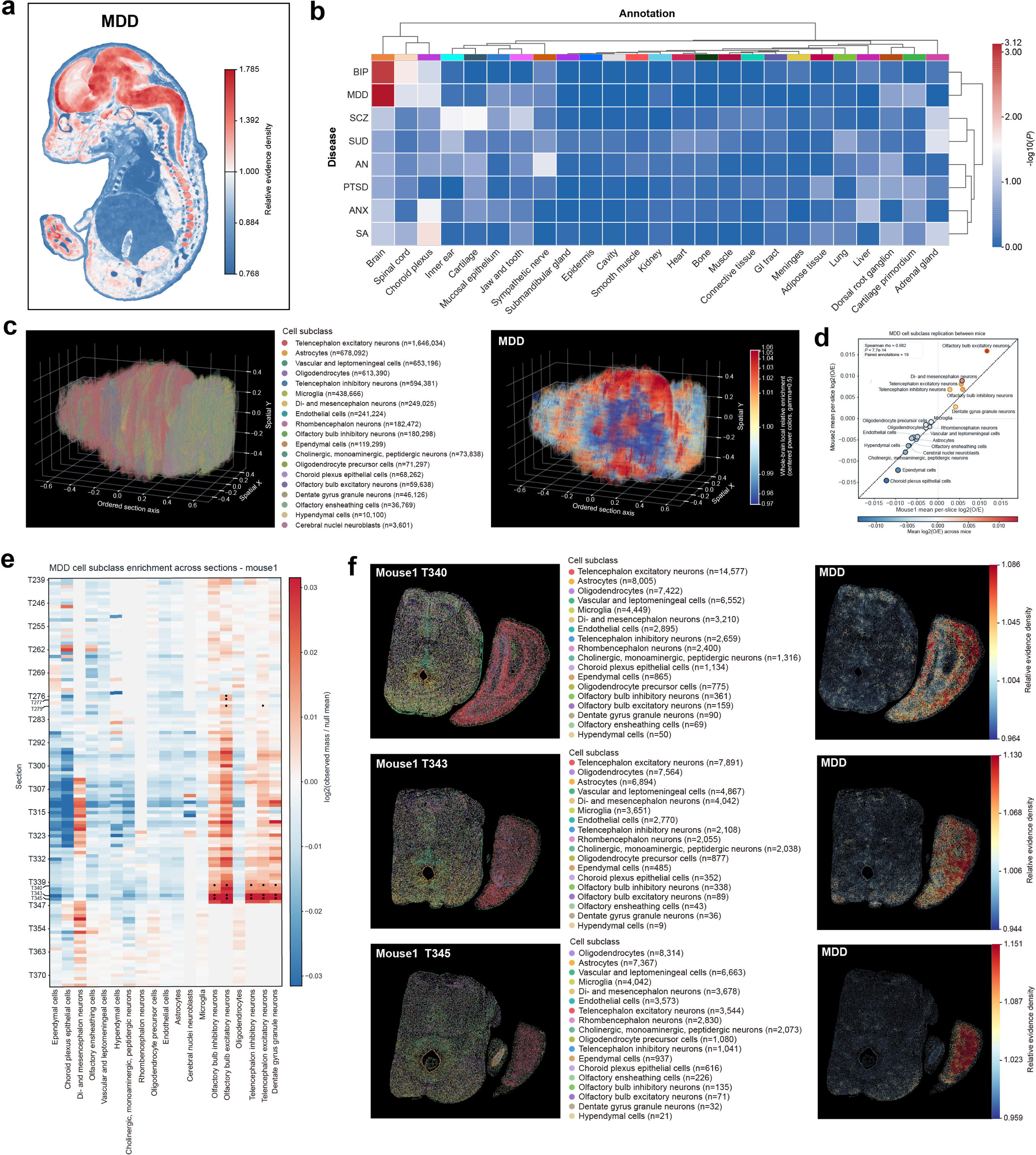
Spatial distribution of psychiatric genetic associations in the mouse embryo and brain. **a,** LCSR-SGK relative evidence density for MDD in the E16.5 mouse embryo. **b,** Hierarchically clustered nominal −log₁₀(*P*) across 25 embryonic tissue annotations for BIP, MDD, SCZ, SUD, AN, PTSD, ANX and SA. **c,** Whole-brain cell-subclass annotations (left) and MDD local relative enrichment (right), reconstructed from ordered atlas sections and within-section coordinates. Local relative enrichment is scaled to uniform within-section density (1). **d,** Between-mouse concordance for 19 shared cell subclasses in MDD. Each point represents the mean section-level log₂(O/E) for one subclass in each mouse; colour indicates the mean across mice, and the diagonal marks equality (Spearman’s ρ = 0.982, *P* = 7.74 × 10⁻¹⁴). **e,** Cell-subclass log₂(O/E) across Mouse1 sections. Black dots indicate FDR < 0.05 after Benjamini-Hochberg correction within each section and annotation level; grey cells indicate unavailable annotations. **f,** Cell-subclass annotations (left) and MDD relative evidence density (right) for Mouse1 sections T340, T343 and T345. Maps show cell counts and section-specific colour scales. The same MDD GWAS was projected onto 123 Mouse1 and 72 Mouse2 sections. BIP, bipolar disorder; MDD, major depressive disorder; SCZ, schizophrenia; SUD, substance use disorder; AN, anorexia nervosa; PTSD, post-traumatic stress disorder; ANX, anxiety; SA, suicide attempt; O/E, ratio of observed evidence mass to mean matched-null mass.

We analyzed 195 brain sections, comprising 123 sections from Mouse1 and 72 from Mouse2, and assessed genetic evidence enrichment across brain regions and cell subclasses for each trait (Fig. 4c-f and Supplementary Figs. S6-S8). For MDD, significant enrichment was detected in olfactory bulb excitatory neurons in six sections from Mouse1 and eight from Mouse2, with recurrent enrichment also observed in telencephalic excitatory and inhibitory neuronal populations (Supplementary Table S26). For SA, significant enrichment was detected in astrocytes in 27 and 30 sections and in the cerebellar cortex molecular layer in 13 and 28 sections from Mouse1 and Mouse2, respectively (Supplementary Tables S25 and S26). SCZ-associated evidence was significantly enriched in telencephalic excitatory neurons in 10 sections from Mouse1 and seven from Mouse2, with heterogeneous enrichment patterns across anatomical regions (Extended Data Fig. 8). All significant associations were identified under within-section FDR control, and sections from the same mouse were treated as repeated observations rather than independent biological replicates.

To assess the consistency of spatial genetic associations between the two mice, we calculated the mean log₂(observed/expected) enrichment across sections for each shared annotation within each mouse and compared annotation-level enrichment profiles using Spearman correlations (Fig. 4d, Extended Data Fig. 9 and Supplementary Tables S27-S29). For MDD, enrichment profiles were highly correlated between mice across 19 cell subclasses (ρ = 0.982, *P* = 7.74 × 10⁻¹⁴) and 24 brain regions (ρ = 0.830, *P* = 5.12 × 10⁻⁷). Similarly, SA showed correlations of 0.965 and 0.918 across cell subclasses and brain regions, respectively, with corresponding values of 0.937 and 0.804 for SCZ (Supplementary Table S29). Positive correlations were observed for all eight traits at both annotation levels, although absolute enrichment was often modest and the number of significant annotations varied among traits. These results reveal consistent annotation-level enrichment patterns between the two mice and highlight distinct regional and cellular distributions of genetic associations among psychiatric and neurobehavioral traits.

### LCSR prioritizes candidate disease genes for cell-type-specific genetic analysis

To identify candidate genes contributing to psychiatric trait-associated cellular enrichment, we decomposed the spatial associations into individual genetic signal-SNP-gene-cell routes. For MDD, eight genes (*CCDC68*, *DLC1*, *LRFN5*, *LRRIQ3*, *NUDT12*, *PCDH9*, *SDK1* and *TCF4*) ranked among the top ten genes in all five selected neuronal subclasses (Fig. 5a and Supplementary Table S30). We traced the genetic signals contributing to these genes and quantified the distribution of gene-level evidence across cell subclasses in brain sections from both mice (Fig. 5b,c and Supplementary Table S31). Applying the same approach to SA and SCZ identified nine genes shared across ten selected cell subclasses and eight genes shared across eight selected cell subclasses, respectively (Extended Data Fig. 10a,b,e,f). These analyses linked cellular enrichment patterns to their constituent genetic signals and candidate genes.

**Fig. 5.**
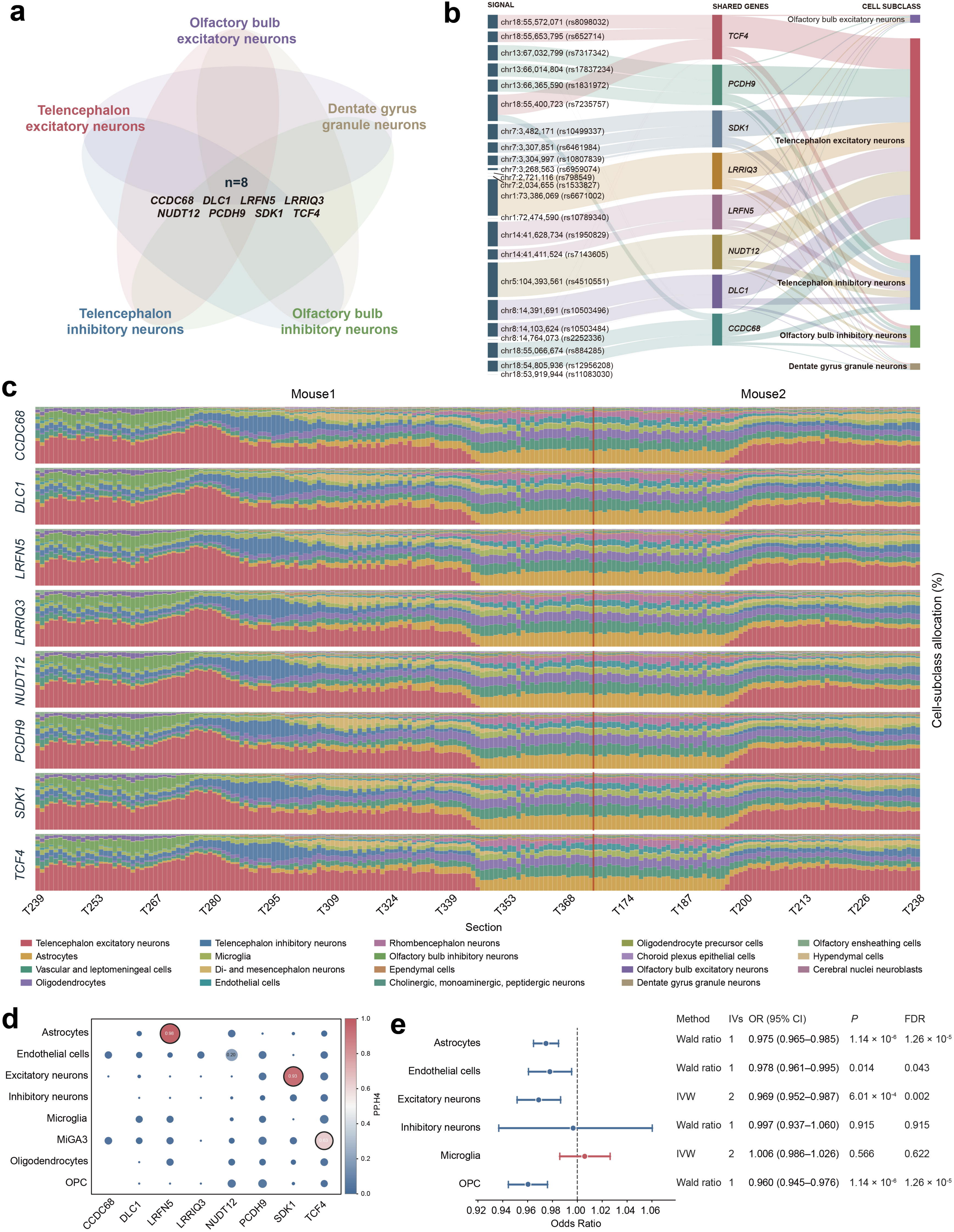
Genetic evidence routes and cell-type-specific follow-up for MDD. **a,** Eight genes were among the top ten in each of the five selected neuronal subclasses, ranked by evidence allocated to each subclass. Allocations were first averaged across sections representing each subclass within each mouse and then averaged equally across mice. **b,** Sankey diagram showing evidence flow from genetic signals through the eight shared genes to the five selected subclasses. Labels give GRCh38 positions and SNP identifiers. Link widths represent the evidence contributions within the displayed routes, with incoming gene mass restricted to the fraction reaching the five target subclasses. **c,** Cell-subclass allocations for the same genes across 123 Mouse1 and 72 Mouse2 sections. Each bar represents one gene in one section; colours show the fraction assigned to each annotated subclass after normalization within that gene and section. **d,** Approximate Bayes factor (ABF) colocalization between the MDD GWAS and human brain cell-type-specific cis-eQTL signals. Dot colour and size represent PP.H4 under the single-causal-variant model (*p*₁₂ = 10⁻⁵). Black outlines mark PP.H4 ≥ 0.60. **e,** Mendelian randomization (MR) estimates for genetically proxied *SDK1* expression and MDD in cell types with eligible instruments. Points and horizontal lines show odds ratios (ORs) and 95% confidence intervals. Blue denotes OR < 1, red denotes OR > 1, and the dashed line marks OR = 1. The Wald ratio was used for one instrument and inverse-variance weighting (IVW) for multiple instruments. The forest plot reports two-sided *P* values and within-cell-type FDR. Human cis-eQTL data are from SingleBrain. PP.H4, posterior probability of a shared causal variant; IVW, inverse-variance weighted; OPC, oligodendrocyte precursor cells; MiGA3, additional microglial cis-eQTL analysis label.

To further evaluate the genetic support for these candidate genes in human brain cell types, we performed cell-type-specific cis-eQTL-based Mendelian randomization (MR) and approximate Bayes factor colocalization analyses^27,28^. For MDD, genetically predicted *SDK1* expression in excitatory neurons was inversely associated with disease risk (β = −0.0316, FDR = 0.00180), with strong colocalization support for a shared genetic association signal (PP.H4 = 0.932; Fig. 5d,e and Supplementary Tables S32 and S33). For SA, MR and colocalization supported the association of *FURIN* expression in excitatory neurons with suicide attempt (β = −0.309, FDR = 2.14 × 10⁻⁷, PP.H4 = 0.998). Similarly, *DPYD* expression in oligodendrocytes was inversely associated with SCZ risk (β = −0.712, FDR = 1.06 × 10⁻¹⁸, PP.H4 = 0.986; Extended Data Fig. 10c,d,g,h and Supplementary Table S33). MR and colocalization did not consistently support the same gene-cell pairs. For example, *LRFN5* in astrocytes showed strong colocalization support for MDD but lacked eligible MR instruments, whereas some gene-cell pairs with strong MR associations lacked colocalization support. The combined evidence from spatial attribution, cell-type-specific MR and colocalization further prioritized candidate gene-cell pairs for functional investigation of psychiatric traits.

## Discussion

Identifying the tissues and cell populations associated with complex traits is an important step towards understanding their genetic basis. However, spatial enrichment alone does not necessarily distinguish whether similar associations arise from shared or distinct genetic signals, or how the evidence from an individual signal is distributed across different cell populations. Here, we developed LCSR to address these questions by conserving the evidence assigned to each genetic association signal and retaining its contribution to individual SNP-gene-space routes. Across 77 complex traits, LCSR improved tissue prioritization relative to gsMap at comparable reference-based false-positive rates. Application to psychiatric and neurobehavioral traits further illustrated how spatial genetic associations can be traced to individual genetic signals and candidate genes, providing a basis for cell-type-informed functional investigation.

A central feature of LCSR is the conservation of genetic evidence across successive mapping stages. In many-to-many genetic mappings, evidence can accumulate as a function of the number of candidate connections or the magnitude of spatial expression scores, rather than the genetic support assigned to the original association signal. Normalization at the SNP-to-gene and gene-to-space stages constrains these contributions and separates the amount of genetic evidence assigned to a candidate gene from its distribution across spatial locations. In particular, gene-wise normalization makes spatial allocation invariant to uniform multiplicative changes in the spatial scores of individual genes. By contrast, global-only normalization can alter the relative contributions of genes even when the total evidence mass is preserved. The ablation analyses and known-truth simulations illustrate the consequences of these normalization strategies for tissue attribution and target recovery. Although conservation does not itself ensure accurate biological mapping, it prevents changes in evidence mass arising solely from the multiplicity or scale of downstream mappings.

Heritability enrichment and other transcriptome-based approaches have established the importance of cellular identity in the genetic architecture of complex traits^12,19^. LCSR addresses a complementary question by estimating how evidence from individual fine-mapped association signals is distributed across candidate genes and spatial locations. In our benchmark, both LCSR-SGK and LCSR-GSS recovered more predefined core positive tissues than gsMap at comparable reference-based false-positive rates, and this pattern was maintained when partial relevance was assigned to related or ambiguous tissues. The improved recovery observed with both spatial backends indicates that genetic evidence allocation and statistical inference contribute to tissue prioritization beyond the choice of spatial expression model, although the individual contributions of these components remain to be fully resolved. The modular design of LCSR also allows alternative regulatory annotations and spatial expression models to be incorporated without altering the input signal masses. In particular, cell-type-specific enhancer-gene maps^6,7^ could refine SNP-to-gene allocation and improve the biological resolution of candidate regulatory routes.

In MDD, the recurrent enrichment of excitatory and inhibitory neuronal subclasses is consistent with genetic studies implicating synaptic organization and neuronal populations in depression^29^, as well as human prefrontal chromatin accessibility data implicating deep-layer excitatory neurons^30^. Among the prioritized genes, *SDK1* showed an inverse cis-eQTL MR association with MDD and strong colocalization support in excitatory neurons. Previous experimental studies have demonstrated region-dependent effects of *Sdk1* expression on stress-related behaviours in mice: overexpression in the prefrontal cortex increased resilience to social defeat, whereas overexpression in the ventral hippocampus increased susceptibility^31^. Ventral hippocampal overexpression also altered a brain-wide electrophysiological signature of stress vulnerability^32^. These findings emphasize that genetic associations estimated across broad neuronal populations may not capture region- or subtype-dependent effects. The prioritization of *SDK1* therefore provides a rationale for investigating its contribution to depression-related phenotypes in anatomically and molecularly defined neuronal populations.

For SCZ, the recurrent enrichment of telencephalic excitatory neurons agrees with large-scale genetic studies implicating neuronal populations in common-variant susceptibility^33^. At the individual gene level, however, MR and colocalization analyses prioritized *DPYD* in oligodendrocytes. A previous study integrating SCZ-associated splicing quantitative trait loci with GWAS also prioritized *DPYD* and reported its preferential expression in oligodendrocytes^34^. *DPYD* encodes dihydropyrimidine dehydrogenase, which catalyses the initial step in pyrimidine degradation^35^. Given the reported white-matter abnormalities in SCZ^36^, it would be of interest to determine whether genetically regulated *DPYD* expression or splicing influences oligodendrocyte metabolism or myelin-related functions. Whether these expression- and splicing-associated findings reflect the same regulatory variant or molecular process remains unresolved. The prioritization of *DPYD* in oligodendrocytes illustrates the value of examining individual gene-cell associations that may not be apparent from the predominant neuronal enrichment pattern of SCZ.

The genetic architecture of SA partly overlaps with that of psychiatric disorders but also includes associations not fully accounted for by these disorders^37^. LCSR identified recurrent enrichment in astrocytes and the molecular layer of the cerebellar cortex. The astrocytic associations are of interest given previous postmortem studies reporting alterations in astrocyte populations in individuals with depression who died by suicide^38^. The cerebellum has established roles in cognitive and affective regulation^39^, and altered cerebellar activity has been reported in young adults with a history of SA without diagnosed psychiatric disorders^40^. Localization of SA-associated genetic evidence to the cerebellar molecular layer provides a more anatomically restricted hypothesis for investigating the contribution of cerebellar circuits to suicidal behaviour. At the gene level, MR and colocalization prioritized *FURIN* in excitatory neurons, consistent with the identification of *FURIN* in a previous SA GWAS^37^. Experimental perturbation of a SCZ-associated regulatory variant affecting *FURIN*, together with other risk genes, has implicated these genes in neuronal synaptic phenotypes^41^. Whether the astrocytic and cerebellar associations and the neuronal association involving *FURIN* arise from shared or distinct genetic signals remains to be determined.

The decomposition of spatial associations into individual genetic contributions also has implications for the study of genetically correlated traits. Enrichment of the same cell population across psychiatric disorders may reflect shared genetic associations or distinct sets of loci acting within the same cellular environment. Conversely, a shared genetic locus may contribute to different spatial or cellular associations across traits. Joint fine-mapping and comparison of signal-level spatial allocations could help distinguish these possibilities. Extending such analyses across developmental stages, anatomical regions and cellular states could further determine how the inferred spatial contributions of genetic signals vary with changes in gene regulation and expression.

Several limitations should be considered when interpreting our findings. First, restricting the analysis to genome-wide significant LD blocks and successfully fine-mapped signals limits the representation of diffuse polygenic effects. The squared GWAS Z-score used to define signal mass is dependent on statistical power and does not retain the direction of allelic effects or directly quantify heritability. Second, the accuracy of individual mapping routes depends on LD estimation, fine-mapping, and the coverage and accuracy of regulatory annotations^5,23^. The matched LD-block empirical null controls selected features of genomic and gene-mapping architecture but does not fully account for LD structure or uncertainty in signal-specific posterior weights. Third, the tissue benchmark was based on a single mouse embryonic section, and the predefined tissue relevance categories represent anatomical expectations rather than established causal relationships. Further evaluation across independent spatial datasets and human tissues is needed to establish the generalizability of LCSR. Fourth, the whole-brain analysis included 195 sections from two mice. Although annotation-level enrichment profiles were highly correlated between the two animals, these comparisons used the same human GWAS and do not constitute independent genetic replication. Cross-species differences in gene regulation and cellular organization may also affect the interpretation of human genetic associations using mouse spatial references^25,26^. Finally, cell-type-specific MR and colocalization provide complementary genetic evidence but remain dependent on instrument validity, statistical power and the assumptions of the underlying models. Associations detected in one cell type do not establish that the effects are restricted to that population. The prioritized gene-cell pairs therefore require further genetic and experimental investigation.

By preserving the evidence assigned to individual genetic signals and retaining its distribution across variants, genes and spatial locations, LCSR extends spatial genetic association analysis beyond the identification of trait-relevant tissues and cells. Its ability to distinguish the genetic contributions underlying spatial associations provides a means of investigating genetic heterogeneity across cell populations and prioritizing candidate genes for functional studies. Linking the genetic architecture of complex traits to the spatial organization of biological systems may ultimately help explain how shared and distinct genetic associations contribute to different cellular and anatomical manifestations of disease.

## Data Availability

Supplementary Table S1 lists the GWAS studies and access status. Brain cell-type-specific cis-eQTL summary statistics are available from SingleBrain (https://zenodo.org/records/14908182). The E16.5_E1S1 embryo section is available from MOSTA (https://db.cngb.org/stomics/mosta/download/). The Mouse Brain Atlas (https://mouse.digital-brain.cn/spatial-omics/) provides the 123 Mouse1 and 72 Mouse2 sections.
The GRCh38 EUR LD block boundaries (pyrho_EUR_LD_blocks.bed) are available from LDblocks_GRCh38 (https://github.com/jmacdon/LDblocks_GRCh38). The 1000G EUR LD panel and signed LD matrices were derived from the high-coverage 1000 Genomes Project GRCh38 dataset (633 EUR individuals), available through the International Genome Sample Resource (IGSR, https://www.internationalgenome.org/data-portal/data-collection/30x-grch38). The original CRISPR perturbation data are reported in Supplementary Table 3 of Fulco et al. (https://doi.org/10.1038/s41588-019-0538-0). The interactive 3D visualizations for the 8 psychiatric and neurobehavioral traits are publicly available on Zenodo (https://doi.org/10.5281/zenodo.24708046).

## Methods

### GWAS and spatial transcriptomic data sources

The tissue-prioritization benchmark comprised 77 GWAS traits with results available for LCSR-SGK, LCSR-GSS and gsMap. Each GWAS was processed separately, using a common SNP-to-gene mapping procedure across traits. The GWAS sources, sample sizes, ancestry and genomic inflation factors are provided in Supplementary Table S1.

The E16.5_E1S1 Stereo-seq section from the mouse organogenesis atlas^25^ was annotated into 25 tissue categories. The whole-mouse-brain spatial transcriptomic atlas^26^ comprised 195 sections, including 123 from Mouse1 and 72 from Mouse2 (Supplementary Table S2). Each section included an expression matrix, spatial coordinates and biological annotations. Mouse gene identifiers were mapped to human gene symbols using the same mouse-to-human gene mapping file as gsMap, and each section was treated as a separate spatial reference.

### GWAS harmonization and block-specific fine-mapping

We harmonized GWAS summary statistics to GRCh38, converting coordinates from GRCh37/hg19 where necessary using the UCSC liftOver utility and the hg19ToHg38.over.chain.gz chain file, before matching variants to a European-ancestry LD reference panel comprising 633 individuals^42,43^. SNPs with duplicate identifiers, invalid association statistics or sample sizes, or incompatible alleles were excluded. Signed Z-scores were aligned to the reference effect alleles. The retained SNPs were assigned by genomic position to predefined, non-overlapping GRCh38 EUR LD blocks from the LDblocks_GRCh38 resource (pyrho_EUR_LD_blocks.bed). These blocks were defined using LDetect^44^, with population-specific fine-scale recombination maps inferred using pyrho^45^. We fine-mapped blocks containing at least one genome-wide significant SNP (*P* < 5 × 10⁻⁸).

We applied SuSiE-RSS (implemented in susieR v0.16.6) separately to each selected LD block, using the harmonized signed Z-scores, the corresponding signed LD correlation matrix and the rounded median GWAS sample size across retained SNPs. We allowed up to 10 single-effect components and 1,000 iterations, with residual-variance estimation disabled. We also specified the LD reference-panel sample size (R_finite = 633) to account for uncertainty arising from finite-reference LD estimation. We extracted 95% credible sets with a minimum absolute pairwise LD correlation of 0.5 and removed duplicate sets. Only components with retained credible sets were carried forward to subsequent analyses. Missing or incompatible LD resources and unsuccessful model fits were documented (Supplementary Note 1).

For each retained SuSiE single-effect component *s*, hereafter referred to as a signal, let *v_s_* denote the set of SNPs retained in its fitted LD block, and let α_sv_ denote the component-specific posterior weight assigned to SNP *v*. We normalized these weights across all SNPs in *v_s_* to obtain the signal-specific SNP allocation:

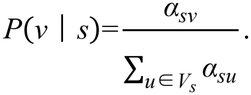

We propagated the normalized component-specific weights across all retained SNPs, including those outside the 95% credible set *C_s_*. These are distinct from marginal posterior inclusion probabilities. These weights represent component-specific posterior support and are distinct from marginal posterior inclusion probabilities, which aggregate support across single-effect components. For each signal, we selected the SNP within *C_s_* with the largest absolute GWAS Z-score as the anchor SNP and defined the signal-specific evidence mass as the squared Z-score of this SNP:

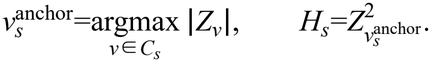

The non-negative score *H_s_* defines the amount of evidence assigned to signal *s* for downstream allocation. Because it is derived from the squared GWAS Z-score, it reflects the statistical strength of the association and is influenced by GWAS power. It does not estimate heritability, causal probability or effect size. Absolute evidence masses were therefore interpreted within each trait.

### SNP-to-gene mapping and regulatory benchmark

For each prepared SNP *v*, the candidate gene set *G_v_* included genes with a transcription start site (TSS) within 500 kb of the SNP, together with additional same-chromosome genes supported by the activity-by-contact (ABC) annotation^24^. If no gene met either criterion, the nearest same-chromosome gene based on TSS distance was selected. For each SNP-gene pair, we calculated the absolute distance between the SNP and the gene TSS in base pairs *d_vg_*, its transformed value *D_vg_*=-*d_vg_*/100,000 and the corresponding ABC feature *A_vg_*. The ABC feature was set to zero for pairs without ABC support. We then calculated the fixed distance-plus-ABC (DA) score as follows:

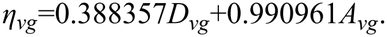

The SNP-to-gene allocation weights were calculated by applying a softmax transformation to the DA scores across the candidate genes:

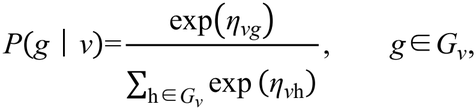

For genes outside the candidate set *G_v_*, the allocation weight was set to zero. The weights sum to one for each SNP and represent its relative allocation across candidate genes; they are not calibrated probabilities of regulatory effects. The same DA coefficients were used across all traits (Supplementary Note 1).

The regulatory benchmark comprised 3,716 CRISPR-tested regulatory element-gene pairs^24^, including 201 regulated and 3,515 unregulated pairs. We evaluated six feature combinations incorporating SNP-to-TSS distance, ABC support, chromatin-contact information and GeneHancer annotations^46^ using out-of-fold predictions from locus-grouped nested cross-validation, with five outer folds and four inner folds. Locus groups were kept intact in both cross-validation stages to prevent pairs from the same locus from being split between training and validation sets. Predictive performance was assessed using AUROC and AUPRC, with AUPRC summarized by average precision. We estimated 95% confidence intervals using 5,000 locus-group bootstrap replicates. In each replicate, AUROC and average precision were recalculated from the fixed out-of-fold predictions. Identical locus-group resampling draws were used across feature combinations to enable paired comparisons. We also quantified GeneHancer coverage among benchmark pairs and genome-wide distance-plus-ABC (DA) SNP-gene pairs, and determined the proportion of SNPs for which adding GeneHancer changed the top-ranked candidate gene. The primary LCSR analyses used the DA model, whereas GeneHancer-augmented models were evaluated separately (Extended Data Fig. 1, Supplementary Tables S3-S5 and Supplementary Note 1).

### Signal-to-gene evidence allocation

We combined the signal-specific SNP weights *P*(*v* ∣ *s*) with the SNP-to-gene allocation weights *P*(*g* ∣ *v*) to derive the gene-allocation distribution for each signal:

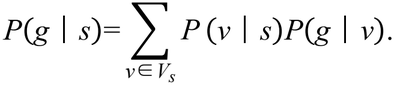

The evidence assigned to gene (g) from signal (s) was then calculated as:

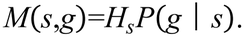

Summing across signals yielded the total gene-level evidence *M_g_* for each gene within a trait:

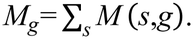

When every SNP maps to a candidate gene set, the signal-specific gene weights sum to one. We checked completeness and normalization before spatial allocation (Supplementary Note 2).

### Gene-to-space allocation kernels

For a given spatial section, let *i*=1,…,n index the spatial observations, with spatial coordinates **x***_i_* and biological annotation *a(i)*. Each spatial backend independently generates a gene-conditional distribution over these observations without using GWAS data. Both backends share the same upstream genetic evidence and downstream inference procedure, differing only in how gene-level evidence is distributed across spatial observations.

### Soft multi-scale spatial gene kernel (SGK)

SGK uses local expression coherence to distribute genetic evidence across spatial observations without training a graph neural network. We normalized the count-layer expression matrix to a total of 10,000 counts per observation and log-transformed the values. Up to 3,000 highly variable genes were selected using the Seurat v3 method as implemented in Scanpy^47,48^. Expression values were centered to zero mean and scaled to unit variance, followed by clipping to the interval [−10, 10] before principal component analysis (PCA), retaining up to 300 principal components. The PCA representation was used to estimate transcriptional similarity between observations, whereas the normalized log-expression matrix was used to construct gene-specific expression profiles.

For each spatial observation *i*, we identified its spatial nearest neighbours at three neighbourhood sizes, *k*∈{21,51,101}, excluding the focal observation. Let *d_ij_* bdenote the spatial distance between observations *i* and *j*, 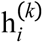 the distance from observation *i* to its *k*− th nearest neighbour, and *c_ij_* the cosine similarity between their PCA representations. We combined spatial proximity and transcriptional similarity to define the joint spatial and expression affinity:

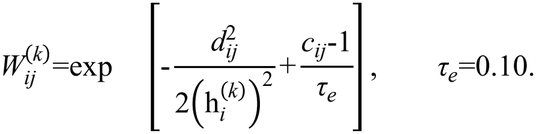

Within each neighbourhood, we normalized the joint affinities across neighbouring observations and used the resulting weights to calculate the leave-self-out smoothed expression of gene *g* at observation *i* for each neighbourhood size *k*, denoted by 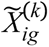 at each scale. We then calculated the Pearson correlation *r_gk_* between the observed and smoothed expression profiles of gene *g* across all observations in the section. These correlations were converted into gene-specific weights across neighbourhood scales using a softmax transformation:

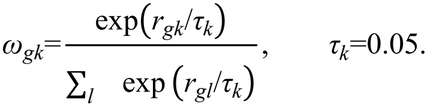

The multi-scale smoothed expression 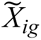 and the spatial reliability coefficient *ρ_g_* were calculated as follows:

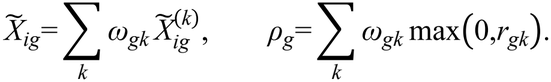

We constructed an informative spatial profile for each gene from the positive deviations of its multi-scale smoothed expression from the section-wide mean:

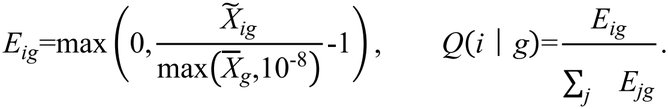

For genes without positive deviations, we assigned a uniform spatial profile and set the spatial reliability coefficient to zero. The final SGK allocation weights were obtained by shrinking the informative spatial profile towards a uniform distribution across observations according to the gene-specific spatial reliability coefficient:

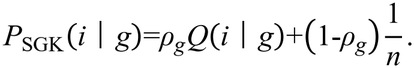

For each gene, we renormalized the SGK allocation weights to sum to one across all spatial observations and summed these weights within each biological annotation to obtain the annotation-level allocation weights *P*_SGK_ (*a*∣*g*) = ∑*_i_*_:*a*(*i*) =a_ *P*_SGK_ (*i*∣*g*). Details of neighbourhood construction, expression smoothing, numerical safeguards and normalization are provided in Supplementary Note 3.

### Gene spatial specificity (GSS)

We implemented the GSS procedure from gsMap (v1.73.7)^19^, including graph-based representation learning and local gene-specificity scoring. The procedure used 3,000 input features and 300 principal components, considered 101 spatial candidates and selected 21 neighbours. In LCSR, the non-negative GSS scores were normalized separately for each gene to obtain gene-specific annotation allocation weights:

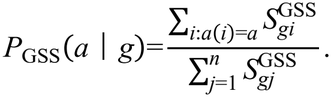

The GSS scoring procedure itself remained unchanged; only the normalization step converted the original scores into allocation weights. Observation-level allocation weights were defined analogously (Supplementary Note 3).

For genes lacking an informative spatial profile under either backend, we assigned an annotation-size background distribution, where *n_a_* denotes the number of spatial observations in annotation *a*. This fallback preserves the incoming gene-level evidence and distributes it across annotations in proportion to their sizes.

### Conservation-constrained evidence routing

For each route linking a genetic signal *s* to SNP *v*, gene *g* and spatial annotation *a*, we assigned the following evidence mass:

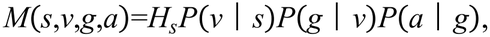

Here, *P*(*a*∣*g*) denotes the gene-to-annotation allocation weight obtained from either SGK or GSS. Summing the route-level contributions across SNPs and genes gives the total evidence mass assigned by signal *s* to annotation *a*:

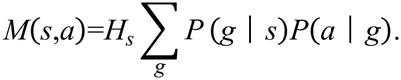

Summing the signal-specific spatial contributions across all retained signals yielded the observed evidence mass for each annotation:

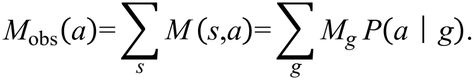

Because the conditional allocation weights are normalized at each mapping stage, the total evidence mass is conserved across annotations, provided that all mappings are complete and the annotations form a non-overlapping, exhaustive partition:

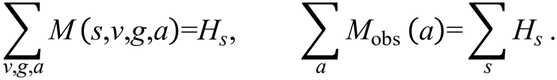

This conservation identity preserves the total genetic evidence while retaining the contribution of each individual signal-SNP-gene-annotation route.

To generate spot-level spatial maps, we replaced the gene-to-annotation allocation weight *P*(*a*∣*g*) with the corresponding gene-to-observation allocation weight *P*(*i*∣*g)*. For spatial visualization, the genetic evidence allocated to each observation was expressed as a fraction of the total trait-associated evidence. Relative evidence density was calculated as:

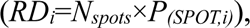

where *N_spots_* denotes the total number of spatial observations in the section and *P_(SPOT,i)_* is the fraction of total trait-associated evidence allocated to observation *i*. The resulting values were projected onto the original spatial coordinates and visualized using a continuous colour scale. Values above and below 1 indicate higher and lower evidence density, respectively, relative to uniform allocation across all observations. These allocation fractions represent relative genetic evidence under the model and do not estimate additive causal effects or mediation probabilities. Marginal decompositions and contribution fractions are defined in Supplementary Note 2.

### Matched LD-block empirical null model

The trait-specific empirical null model matched LD blocks using four features describing their genomic and gene-mapping architecture. For each prepared block *b*, the feature vector is

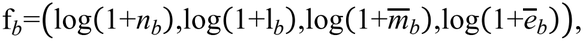

where *n_b_* is the SNP count, l*_b_* is the genomic span, 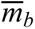 is the mean candidate-gene count per SNP and 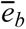 is the mean effective gene count per SNP. The effective gene count is the reciprocal of the sum of squared SNP-to-gene allocation weights. We standardized the features using the median and median absolute deviation (MAD) and ranked donor blocks by Euclidean distance.

For each source block containing *J_b_* retained signals, we constructed a donor pool comprising the 50 nearest eligible blocks with at least *J_b_* prepared SNPs. The source block was assigned an infinite self-distance to ensure that it was ranked last and excluded from its own donor pool. Other associated blocks remained eligible as donors. In each of 20,000 replicates, we drew one donor block uniformly from the donor pool of each source block and sampled *J_b_* distinct pseudo-causal SNPs from that donor block without replacement. Each sampled SNP was assigned the evidence mass *H_s_* of its corresponding original signal *s*. Using the original SNP-to-gene and gene-to-annotation allocation weights, we calculated the SNP-to-annotation allocation profile and the replicate-specific null evidence mass as follows:

The SNP-to-annotation profile was defined as the sum of the gene-level contributions:

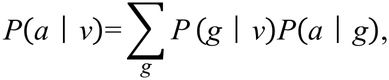

The null evidence mass for annotation *a* in replicate *r* was then calculated by summing the evidence contributions of all pseudo-causal SNPs:

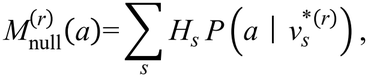

Here, 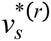 denotes the pseudo-causal SNP assigned to signal *s* in replicate *r*. This procedure preserves the number of retained signals in each source block and the total evidence mass. It matches blocks on the four genomic and gene-mapping features but does not match the full LD correlation matrix. The original SuSiE-RSS fine-mapping results were held fixed throughout resampling, without refitting the model. The resulting null distribution evaluates spatial allocation relative to a matched genomic background while retaining the original GWAS association evidence (Supplementary Note 4).

### Statistical inference of spatial associations

For *R*=20,000 null replicates, we calculated the one-sided empirical *P* value for each annotation *a* as:

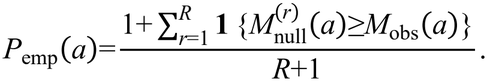

We quantified spatial enrichment using the observed-to-expected (O/E) ratio, defined as the observed annotation-level evidence mass divided by its mean across null replicates:

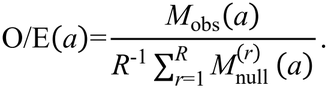

The O/E ratio was reported only when the expected evidence mass was positive. Empirical *P* values were adjusted across annotations within each trait and spatial reference using the Benjamini-Hochberg procedure^49^. For brain-wide analyses, multiple-testing correction was performed separately for each section and annotation level. An adjusted *P* value below 0.05 was considered significant. The matched-error benchmark used separately calibrated significance thresholds.

### Component-wise benchmarking of LCSR and gsMap

To assess the contributions of spatial allocation and conservation-constrained genetic evidence routing, we evaluated two hybrid configurations alongside LCSR-SGK, LCSR-GSS and native gsMap.

In gsMap-SGK, we replaced the native GSS-based spatial distribution of each gene with SGK allocation weights, while preserving the gene’s total GSS marker score across spatial observations. The resulting marker-score matrix was used to calculate spatial LD scores, followed by the native gsMap spatial stratified LD score regression and Cauchy combination procedures. This configuration isolated the contribution of SGK-based spatial allocation while retaining gsMap’s original genetic analysis and statistical inference procedures.

In gsMap-front with LCSR empirical inference, we replaced LCSR’s conservation-constrained SNP-to-annotation allocation profiles with raw spatial annotation scores derived from the native gsMap SNP-gene LD-score weights and GSS marker scores. We retained LCSR’s genetic signal representation, within-signal SNP posterior weights, signal evidence masses and matched LD-block resampling procedure. Observed and null annotation scores were calculated as genetic signal-weighted averages, without imposing SNP-to-gene or gene-to-space conservation constraints. This configuration assessed the contribution of conservation-constrained evidence routing relative to the native gsMap spatial annotation approach under a common empirical inference procedure.

For each hybrid configuration, tissue-level empirical *P* values were adjusted across the 25 annotations within each trait using the Benjamini-Hochberg procedure^49^. Detailed methodological formulations are provided in Supplementary Note 5 (Supplementary Tables S6-S8).

### Evaluation of tissue prioritization

We compared LCSR-SGK, LCSR-GSS and native gsMap^19^ using the same embryonic spatial reference and GWAS traits. For IQ, MCHC and height, we additionally evaluated component-level configurations to distinguish the contributions of the spatial backend from those of the genetic evidence routing and statistical inference procedures. Tissues were classified using predefined, method-independent reference labels as core positive, related/ambiguous or strict negative (Supplementary Tables S7 and S17). These labels reflect anatomical expectations rather than causal tissue assignments or statistical null classifications. Comparisons based on each method’s own significance threshold were considered descriptive.

For the 77-GWAS comparison, nominal *P* values were converted to -log_10_(*P*) scores. For each method and held-out trait, a significance threshold was calibrated using strict-negative annotations from the other 76 traits to target a 5% training false-positive rate (FPR). An annotation was called significant if its score exceeded the calibrated threshold. Related/ambiguous annotations were excluded from threshold calibration. FPR was calculated as the fraction of strict-negative annotations called significant, whereas core-positive recovery was calculated as the fraction of core-positive annotations called significant. Core-positive recovery was evaluated among the 58 traits with at least one core-positive annotation, comprising 69 trait-tissue pairs. Macro estimates assigned equal weight to each trait, whereas pooled estimates assigned equal weight to each trait-tissue pair. We obtained 95% percentile bootstrap confidence intervals using 10,000 trait-level resamples. Method comparisons were performed using paired two-sided Wilcoxon signed-rank tests, with Holm adjustment across the three method contrasts^50^. To evaluate tissue prioritization across all 77 traits while accounting for uncertainty in tissue relevance, we additionally calculated graded recall by assigning related/ambiguous annotations partial relevance weights of 0.25, 0.50 or 0.75, while assigning core-positive annotations a weight of 1 and strict-negative annotations a weight of 0. The original leave-one-trait-out thresholds and corresponding calls were retained for all three relevance weights (Supplementary Note 5 and Supplementary Tables S16-S20).

### Conservation ablation and path decomposition

We compared the full GSS-based LCSR model with three ablated configurations in which SNP-to-gene normalization, gene-to-space normalization, or both were removed. The original genetic signals, signal-specific evidence masses and candidate mapping graph were held fixed across all configurations. Let *T_vg_* and *B_ga_* denote the non-negative SNP-to-gene and gene-to-space scores, respectively, represented by normalized allocation weights or their corresponding raw scores depending on the ablation. The evidence assigned by signal *s* to annotation *a* under a given model was calculated as:

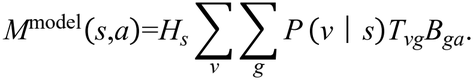

Because total spatial evidence mass can differ among ablation configurations, we compared the proportion of spatial evidence assigned to each biological relevance class, using the total spatial mass under each model as the denominator. We also recorded the absolute evidence mass and its expansion relative to the input evidence mass. Across all 77 GWAS traits, we compared the full model with double ablation using paired, two-sided Wilcoxon signed-rank tests for each of the three relevance classes, with Holm correction across the three comparisons. Representative signals were selected based on the difference between changes in core-positive and strict-negative evidence shares, prioritizing signals for which the core-positive share did not decrease and the strict-negative share did not increase under the full model. For these signals, we reconstructed the SNP-gene-tissue routes using the original allocation weights to illustrate the redistribution of genetic evidence. Supplementary Note 6 describes the corresponding definitions and selection criteria (Supplementary Tables S11-S13 and S21-S23).

### Known-truth simulations and abundance perturbation

We simulated prespecified causal SNP-gene-tissue relationships in 30 independent blocks using real European-ancestry LD structure and 25 simulated tissue annotations. Ten blocks contained a single proximal causal path, ten contained a single distal causal path, and the remaining ten contained two causal paths each, yielding 40 paths in total. The GWAS and eQTL sample sizes were 100,000 and 6,000, respectively. The simulations incorporated LD-dependent signals and noise, together with competing regulatory and expression signals. The prespecified causal identities were withheld from downstream prediction.

We compared three normalization conditions on the same synthetic gene-tissue assay: gene-wise normalization with abundance perturbation (local-nuisance), global-only normalization without perturbation (global baseline), and global-only normalization with perturbation (global-nuisance). For abundance perturbation, each gene was assigned an independent log-normal multiplier (log-scale standard deviation, 1.5), with the same multiplier applied across all tissues for that gene, while the upstream genetic weights were held fixed. All three conditions preserved the same total evidence mass. For each of 20 nuisance realizations per block, recovery was defined as the identification of all prespecified gene-tissue target pairs among the top *K* ranked pairs, where top *K* was the number of true pairs in that block. Recovery frequencies were averaged across nuisance realizations within each block. We compared the three conditions using 10,000 paired, scenario-stratified block-bootstrap replicates. Contributions to exact causal SNP-gene-tissue routes were evaluated separately from contributions to marginal causal nodes. Supplementary Note 7 provides details of the simulation, normalization procedures, post hoc example selection and bootstrap analysis (Extended Data Fig. 3, Supplementary Tables S14 and S15).

### Brain-wide analysis and cell-subclass gene prioritization

We analyzed BIP, MDD, SCZ, SUD, AN, PTSD, ANX and SA using the embryonic and whole-brain spatial references^25,26^. SGK profiles were generated independently for each brain section, while the corresponding trait-specific signal-to-gene evidence was reused across sections. Brain regions and cell subclasses were analyzed separately, with Benjamini-Hochberg (BH) adjustment performed within each trait, section and annotation level. For each annotation and mouse, we counted the number of sections showing significant enrichment (FDR < 0.05) and calculated the mean of the valid section-level log_2_(O/E) values. Between-mouse consistency was assessed using Spearman correlations across the 19 shared cell subclasses and 24 shared brain regions. Sections from the same mouse were treated as repeated observations within a single animal rather than as independent biological replicates (Supplementary Tables S24-S29).

For the shared-gene analysis, we applied a common selection criterion across all traits and retained cell subclasses showing significant enrichment in at least two sections across the two mice. For each selected subclass, gene-to-cell allocation weights were first averaged across sections representing the target within each mouse and then averaged equally across the two mice, yielding the whole-brain allocation weight *P*_WB_(*c*∣*g*). Genes were ranked according to their target-specific evidence for each selected subclass, and genes appearing in the top ten for every selected subclass were retained as shared genes.

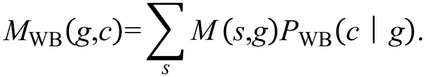

We reconstructed their signal-SNP-gene-cell contributions and used section-level profiles to display evidence allocation across the selected subclasses. Supplementary Note 8 describes the section-averaging procedure and flow normalization (Supplementary Tables S30 and S31).

### 3D visualization of whole-brain spatial genetic evidence

To visualize whole-brain spatial genetic evidence in three dimensions, we integrated the spatial coordinates of individual observations across serial sections using their ordered section positions to establish a common three-dimensional coordinate space. Each observation retained its precomputed LCSR genetic evidence mass and within-section relative evidence density. To characterize local enrichment across sections, we applied a three-dimensional k-nearest-neighbour (KNN) approach using 128 neighbours to aggregate spatially neighbouring evidence, with distance-weighted normalization against the corresponding uniform-within-section background. The resulting whole-brain local relative enrichment scores were mapped back to the original observation coordinates. Cell-subclass and brain-region annotations were visualized using the same coordinates. This procedure was used exclusively for spatial visualization and did not introduce additional spot-level statistical tests; statistical significance was determined from the corresponding section-level annotation analyses. We additionally generated interactive three-dimensional HTML visualizations using Plotly, allowing users to rotate and zoom the reconstructed brain and explore individual spatial observations, their genetic evidence and corresponding anatomical and cellular annotations through interactive hover information.

### Cell-type-specific cis-eQTL Mendelian randomization and colocalization

We evaluated genes prioritized for MDD, SA and SCZ using human brain cell-type-specific cis-eQTL summary statistics from SingleBrain^51^, comprising 983 individuals of European ancestry. The analysis covered seven major cell types and an additional microglial label (MiGA3). GWAS and eQTL variants were harmonized based on rsID and allele orientation. We retained variants with valid GRCh38 coordinates and excluded palindromic variants when allele frequencies were insufficient to resolve their orientation.

For MR, we selected cis-eQTL instruments with *P*<5×10^-8^ and *F*>10, then clumped them with PLINK^52^ ( *r*^2^=0.001, 10-Mb window). We used the Wald ratio for a single instrument and inverse-variance weighted estimation for multiple independent instruments^27,53^. For each trait, we BH-adjusted two-sided *P* values across successful gene-cell tests and separately within each cell type. The within-cell-type correction yielded the reported cell-type-specific FDR. We calculated Cochran’s Q, MR-Egger and weighted-median estimates where applicable. Estimates were unavailable for pairs without eligible instruments.

Approximate Bayes factor colocalization (coloc.abf)^28^ used the full harmonized cis-region overlap, with at least 20 eligible shared variants. The eQTL and GWAS data were modeled as quantitative and case-control traits, respectively. We used primary priors *p*_1_=*p*_2_=10^-4^ and *p*_12_=10^-5^ and evaluated sensitivity to alternative shared-association priors. PP.H4 summarises support for a shared causal variant under the single-causal-variant assumption. We ran MR and colocalization independently and interpreted them together to prioritise gene-cell pairs. (Supplementary Note 8, Supplementary Tables S32 and S33).

### Statistics and reproducibility

Paired comparisons and resampling were performed at the analysis-specific unit. These units were locus groups for the regulatory benchmark, GWAS traits for the tissue-prioritization benchmark and independent LD blocks for the simulation analyses. The tested annotation sets and corresponding multiple-testing families were defined separately for each analysis, as detailed in the relevant sections above. Supplementary Tables S1-S33 provide resource descriptions and numerical results, while Supplementary Notes 1-8 document the mathematical definitions and implementation details of the corresponding analyses.

### Ethics statement

This study reanalysed existing human GWAS and cis-eQTL summary statistics, human LD reference data and published mouse spatial transcriptomic data.

### Reporting summary

The accompanying Nature Portfolio Reporting Summary describes the research design.

### Data availability

Supplementary Table S1 lists the GWAS studies and access status. Brain cell-type-specific cis-eQTL summary statistics are available from SingleBrain (https://zenodo.org/records/14908182). The E16.5_E1S1 embryo section is available from MOSTA (https://db.cngb.org/stomics/mosta/download/). The Mouse Brain Atlas (https://mouse.digital-brain.cn/spatial-omics/) provides the 123 Mouse1 and 72 Mouse2 sections.

The GRCh38 EUR LD block boundaries (pyrho_EUR_LD_blocks.bed) are available from LDblocks_GRCh38 (https://github.com/jmacdon/LDblocks_GRCh38). The 1000G EUR LD panel and signed LD matrices were derived from the high-coverage 1000 Genomes Project GRCh38 dataset (633 EUR individuals), available through the International Genome Sample Resource (IGSR, https://www.internationalgenome.org/data-portal/data-collection/30x-grch38). The original CRISPR perturbation data are reported in Supplementary Table 3 of Fulco et al. (https://doi.org/10.1038/s41588-019-0538-0). The interactive 3D visualizations for the 8 psychiatric and neurobehavioral traits are publicly available on Zenodo (https://doi.org/10.5281/zenodo.24708046).

### Code availability

The LCSR source code, example workflows and computational environment specifications are hosted in a public GitHub repository at https://github.com/JingTianLab/LCSR (release v1.0.0), the corresponding code for reproducing the analyses presented in this study are publicly available on Zenodo (https://doi.org/10.5281/zenodo.24708046).

## Acknowledgements

We thank the participants and investigators of the original GWAS and eQTL studies and the teams that generated the mouse spatial transcriptomic atlases.

## Author contributions

B.Y. conceived the study, developed the LCSR methodology, designed and implemented the computational framework, performed the analyses, interpreted the results, prepared the figures and tables, and wrote the original manuscript. S.S. contributed to data curation, computational analyses and validation. W.H. contributed to data processing, analytical validation and interpretation of results. S.E.Z. contributed to methodological evaluation, biological interpretation and manuscript revision. M.S. contributed to data curation, result validation and visualization. K.T. contributed to scientific interpretation and critical revision of the manuscript. J.T. supervised the study, contributed to study conceptualization and design, provided scientific guidance, and critically revised the manuscript. All authors reviewed and approved the final manuscript.

## Funding

This work was supported by Shaanxi Provincial Key Research and Development Program (grant no. 2026SF-YBXM-621 to J.T.); the National Natural Science Foundation of China (grant no. 32170618 to J.T.)

## Competing interests

The authors declare no competing interests or disclose financial and non-financial interests by author.

## Additional information

**Extended data** is available for this paper at XXX.

**Supplementary information** The accompanying material includes Supplementary Notes 1-8 and Supplementary Tables S1-S33.

**Correspondence and requests for materials** should be addressed to Jing Tian.

---

**Extended Data Fig. 1 | SNP-to-gene mapping features in the CRISPR benchmark and across the genome. a,b,** AUROC (a) and average precision (AUPRC; b) for six feature combinations. Both metrics use out-of-fold predictions from nested cross-validation of 3,716 CRISPR-tested regulatory-element-gene pairs (201 regulated and 3,515 unregulated). **c,** GeneHancer coverage across all benchmark pairs (248/3,716) and separately within the regulated (81/201) and unregulated (167/3,515) groups. **d,** Genome-wide GeneHancer coverage among distance-plus-ABC (DA) edges and SNPs, and the proportion of SNPs for which the top-ranked candidate gene changes after GeneHancer is added (DAG). **e,** Logistic DA model using transformed distance to the TSS and binary ABC support. The background and contours show predicted regulatory probability in the benchmark. Red and blue points indicate regulated and unregulated pairs, respectively, with vertical jitter. D, transformed distance to the TSS; A, activity-by-contact support; C, chromatin contact; G, GeneHancer evidence; GH, GeneHancer; DA, distance-plus-ABC; DAG, distance-plus-ABC plus GeneHancer.

**Extended Data Fig. 2 | Spatial mapping configurations for IQ, MCHC and height.** Columns show IQ, MCHC and height in the E16.5_E1S1 Stereo-seq section. Rows show LCSR-GSS, native gsMap, gsMap-front with LCSR empirical inference and gsMap-SGK. The LCSR-GSS row shows relative evidence density, with 1 indicating uniform allocation within the section; the other rows show spot-level association scores as −log₁₀(*P*). For gsMap-front with LCSR empirical inference, spot-level *P* values are retained from native gsMap, whereas empirical inference is applied at the annotation level. In gsMap-SGK, each gene’s native GSS marker score is redistributed across spots using SGK weights before native gsMap inference. Each row uses its own colour scale. MCHC, mean corpuscular haemoglobin concentration.

**Extended Data Fig. 3 | Conservation of signal mass with GSS and SGK.** The Sankey diagrams trace signal S1 through SNP rs3887727 and candidate genes to 25 tissue annotations using GSS (top) and SGK (bottom). Node labels show absolute allocated mass, rounded for display, and link widths represent the corresponding contributions. Both backends use the same SNP-to-gene allocation and conserve the input mass of 344.36 at the signal, SNP, gene and tissue levels; they differ in how the mass is distributed across tissues. The “Other genes” node groups 43 genes. GSS, gene spatial specificity; SGK, soft multi-scale spatial gene kernel.

**Extended Data Fig. 4 | Recovery of prespecified targets under local and global normalization. a,** Evidence allocation for an illustrative simulated signal with the prespecified causal route rs10171309-*COLEC11*-connective tissue. The three conditions are gene-wise normalization with abundance perturbation (local nuisance), global-only normalization without perturbation (global baseline) and global-only normalization with perturbation (global nuisance). Each condition preserves the input signal mass of 260.80. Node percentages show marginal evidence shares, link widths show allocated evidence, and blue outlines identify the prespecified causal nodes. Other SNPs, genes and tissues are grouped. The perturbation multiplies all tissue scores for each gene by an independent log-normal factor (log-scale standard deviation, 1.5), while fine-mapping posteriors remain fixed. Upstream shares in the global-only diagrams are reweighted to balance the displayed flows. **b,** Recovery of prespecified gene-tissue pairs across 30 independent LD blocks, comprising 10 proximal, 10 distal and 10 two-path blocks (40 prespecified paths). A block is counted as recovered when all true gene-tissue pairs rank among its top K pairs, where K equals the number of true pairs in that block. Heatmap intensity shows recovery frequency over 20 perturbation draws per block; percentages at right show the mean recovery frequency across blocks.

**Extended Data Fig. 5 | Tissue associations and graded recall across 77 GWAS. a-c,** Hierarchically clustered nominal −log₁₀(*P*) across 77 GWAS and 25 embryonic tissue annotations for LCSR-SGK (a), LCSR-GSS (b) and gsMap (c). Black dots indicate significant calls at each method’s own threshold. Colour scales are shown separately. **d,** Graded recall with related/ambiguous tissues assigned weights of 0.25, 0.50 or 0.75. Core-positive tissues have weight 1 and strict-negative tissues have weight 0. Each bar shows the mean fraction of weighted relevance recovered per trait, with all 77 traits weighted equally. Error bars show 95% percentile bootstrap confidence intervals from trait-level resampling. All three weights use the same leave-one-trait-out calls calibrated to target a 5% FPR among strict-negative tissues. See the accompanying abbreviation table for trait labels.

**Extended Data Fig. 6 | Section-level MDD evidence in two mouse brains. a,** Cell-subclass annotations (left) and MDD relative evidence density (right) in Mouse1 sections T276 and T277. **b,** Cell-subclass enrichment across Mouse2 sections, shown as log₂(O/E). Black dots indicate FDR < 0.05 after Benjamini-Hochberg correction within each section and annotation level; grey indicates an unavailable annotation. **c,** Paired annotation and relative evidence density maps for Mouse2 sections T194, T196, T197, T198, T199, T201, T203, T204 and T205. Keys show cell counts and section-specific colour scales. MDD, major depressive disorder; O/E, ratio of observed evidence mass to mean matched-null mass.

**Extended Data Fig. 7 | Spatial distribution and between-mouse concordance of suicide-attempt genetic associations. a,** Relative evidence density for SA in the E16.5 mouse embryo. **b,** 3D maps of SA local relative enrichment in Mouse1 and Mouse2, scaled to uniform within-section density (1). **c,d,** Between-mouse concordance across 24 shared brain regions (c) and 19 shared cell subclasses (d). Each point represents the mean section-level log₂(O/E) for one annotation in each mouse. Colour indicates the mean across mice, and the diagonal marks equality. Spearman’s ρ and *P* values are shown. **e,f,** Section-level log₂(O/E) for brain regions (e) and cell subclasses (f) in Mouse1 (123 sections) and Mouse2 (72 sections). Black dots indicate FDR < 0.05 after Benjamini-Hochberg correction within each section and annotation level; grey denotes unavailable annotations. **g,** Brain-region annotations, cell-subclass annotations and SA relative evidence density (left to right) for Mouse1 T368 and Mouse2 T184. Maps show cell counts and section-specific colour scales. See the accompanying abbreviation table for brain-region codes. SA, suicide attempt; O/E, ratio of observed evidence mass to mean matched-null mass; LCB-CBX-CBXmo, cerebellar cortex, molecular layer.

**Extended Data Fig. 8 | Spatial distribution and between-mouse concordance of schizophrenia genetic associations. a,** Relative evidence density for SCZ in the E16.5 mouse embryo. **b,** 3D maps of SCZ local relative enrichment in Mouse1 and Mouse2, scaled to uniform within-section density (1). **c,d,** Between-mouse concordance across 19 shared cell subclasses (c) and 24 shared brain regions (d). Each point represents the mean section-level log₂(O/E) for one annotation in each mouse. Colour indicates the mean across mice, and the diagonal marks equality. Spearman’s ρ and *P* values are shown. **e,f,** Section-level log₂(O/E) for brain regions (e) and cell subclasses (f) across 123 Mouse1 and 72 Mouse2 sections. Black dots indicate FDR < 0.05 after Benjamini-Hochberg correction within each section and annotation level; grey denotes unavailable annotations. **g,h,** Brain-region annotations, cell-subclass annotations and SCZ relative evidence density (left to right) for Mouse1 T357 and Mouse2 T182 (g), and Mouse1 T345 and Mouse2 T197 (h). Maps show cell counts and section-specific colour scales. See the accompanying abbreviation table for brain-region codes. SCZ, schizophrenia; O/E, ratio of observed evidence mass to mean matched-null mass.

**Extended Data Fig. 9 | Between-mouse concordance of brain-annotation enrichment. a,** Between-mouse concordance across 24 shared brain regions for MDD, BIP, AN, ANX, PTSD and SUD. **b,** Between-mouse concordance across 19 shared cell subclasses for AN, ANX, PTSD and SUD. Each point represents the mean section-level log₂(O/E) for one annotation in Mouse1 and Mouse2. Colour indicates the mean across mice. The diagonal marks equality, and horizontal and vertical reference lines mark zero log₂(O/E). Each plot reports Spearman’s ρ, its *P* value and the number of paired annotations. The same human GWAS was projected onto both mice for each comparison. See the accompanying abbreviation table for trait and brain-region codes. O/E, ratio of observed evidence mass to mean matched-null mass.

**Extended Data Fig. 10 | Shared genetic routes and molecular-genetic follow-up for suicide attempt and schizophrenia. a,e,** Genes in the top ten for every selected cell subclass. The intersections contain nine genes across ten subclasses for SA (a) and eight across eight subclasses for SCZ (e). **b,f,** Sankey diagrams trace evidence from genetic signals through shared genes to selected subclasses for SA (b) and SCZ (f). Labels give GRCh38 positions and SNP IDs; link widths indicate relative contributions. **c,g,** Cell-type-specific cis-eQTL MR estimates for SA (c) and SCZ (g). Points show odds ratios (ORs); black dots mark within-cell-type FDR < 0.05. Red and blue denote OR > 1 and OR < 1, respectively; the scale is centred at OR = 1. Grey indicates unavailable gene-cell estimates. **d,h,** ABF colocalization for SA (d) and SCZ (h). Dot colour and size show PP.H4 under the single-causal-variant model (*p*_₁₂_ = 10^⁻⁵^). Black outlines mark PP.H4 ≥ 0.60; blank cells indicate unavailable estimates. SA, suicide attempt; SCZ, schizophrenia; PP.H4, posterior probability of a shared causal variant.

## Notes

### Competing Interest Statement

The authors have declared no competing interest.

### Clinical Protocols

https://doi.org/10.5281/zenodo.24708046

https://github.com/JingTianLab/LCSR

