## Supplementary Notes for "Conservation-constrained spatial routing of genetic signals to trait-relevant cells"

**Supplementary Note**

**Locus-to-cell Conservation-constrained Spatial Routing (LCSR)**

**Supplementary Note 1. GWAS fine-mapping and SNP-to-gene allocation**

**GWAS and LD harmonization**

We harmonized all GWAS summary statistics to GRCh38. For datasets originally reported using GRCh37/hg19 coordinates, we converted positions using UCSC liftOver with the hg19ToHg38.over.chain.gz chain file^42^; datasets already reported on GRCh38 were retained without coordinate conversion. We standardized the GWAS input to SNP identifiers, effect and other alleles, signed Z-scores and sample sizes. We excluded records with missing or non-finite Z-scores, missing or non-finite sample sizes, or non-positive sample sizes, and removed all records for SNP identifiers that occurred more than once within a GWAS. We matched SNPs by identifier to the European-ancestry LD reference panel comprising 633 individuals^43^ and used its chromosome, position and alleles as the common representation. We retained the original Z-score when allele orientations matched and reversed its sign when the effect and other alleles were exchanged. We allowed strand complements for non-palindromic variants. Palindromic variants required a direct allele match or exchange. We discarded variants with incompatible allele representations.

We used the GRCh38 EUR LD block partition from the LDblocks_GRCh38 resource (pyrho_EUR_LD_blocks.bed). The partition was generated using LDetect^44^, with GRCh38 variant data from the 1000 Genomes Project^43^ and population-specific fine-scale recombination maps inferred using pyrho^45^. We assigned SNPs to these predefined, non-overlapping LD blocks by reference position, converting between one-based SNP coordinates and zero-based, half-open block intervals. Within each block, we aligned the signed SNP correlation matrix to the SNP order in the reference metadata. We fine-mapped blocks with at least one SNP exceeding the two-sided Z-score threshold corresponding to $\text{P}\text{=5×}\text{10}^{\text{−8}}$. The matched genomic background used the complete prepared SNP set, including SNPs outside the selected blocks.

**Signal-specific SNP weights and evidence mass**

We used the summary-statistic implementation of the sum of single effects model (SuSiE-RSS)^23^ to resolve signals in each selected LD block. For block $\text{b}$, let $\text{z}_{\text{b}}$ be the vector of signed GWAS Z-scores and $\text{R}_{\text{b}}$ the corresponding signed LD correlation matrix. We retained SNPs present in both the GWAS and the block-specific matrix, reordered the statistics to the reference SNP order, symmetrized the matrix and set its diagonal to one. We recorded blocks with fewer than two shared SNPs or with missing or incompatible LD resources as unsuccessful.

We fitted SuSiE-RSS (implemented in susieR v0.16.6) using the rounded median GWAS sample size among retained SNPs. We allowed up to ten single-effect components, capped by the number of retained SNPs, and 1,000 iterations. We disabled residual variance estimation and explicitly supplied the LD reference-panel sample size (R_finite = 633) to account for uncertainty arising from finite-reference LD estimation. We extracted 95% credible sets requiring a minimum absolute pairwise LD correlation of 0.5 and removed duplicate sets. Only components with retained credible sets contributed to the allocation. We recorded convergence status and unsuccessful blocks.

For each retained signal $\text{s}$, let $\text{α}_{\text{sv}}$ be the single-effect posterior weight returned by SuSiE-RSS for SNP $\text{v}$ in its LD block. We normalized these weights within each component, separately from the marginal posterior inclusion probability across components.

$$\text{P}\left( \text{v}\text{∣}\text{s} \right)\text{=}\frac{\text{α}_{\text{sv}}}{\sum_{\text{u}\text{∈}\text{V}_{\text{s}}} \text{α}_{\text{su}}}\text{, }\sum_{\text{v}\text{∈}\text{V}_{\text{s}}} \text{P}\left( \text{v}\text{∣}\text{s} \right)\text{=1.}$$

Here, $\text{V}_{\text{s}}$ is the set of retained SNPs in the fitted block. Before normalization, we set non-finite or negative weights to zero and discarded components whose weights summed to zero. We carried all retained SNPs and their component-specific weights into the downstream analysis. The 95% credible set membership was recorded separately.

We selected the SNP with the largest absolute GWAS Z-score in the retained credible set $\text{C}_{\text{s}}$ as the anchor and used its squared Z-score as the signal’s evidence mass

$$\text{v}_{\text{s}}^{\text{anchor}}\text{=}\underset{\text{v}\text{∈}\text{C}_{\text{s}}}{\text{argmax}}\text{ }\left| \text{Z}_{\text{v}} \right|\text{, }\text{H}_{\text{s}}\text{=}\text{Z}_{\text{v}_{\text{s}}^{\text{anchor}}}^{\text{2}}\text{.}$$

The signal-to-SNP evidence mass was then defined as

$$\text{M}\left( \text{s}\text{,}\text{v} \right)\text{=}\text{H}_{\text{s}}\text{P}\left( \text{v}\text{ | }\text{s} \right)\text{.}$$

Summing the SNP masses recovers the original signal mass, $\sum_{\text{v}} \text{M}\left( \text{s}\text{,}\text{v} \right)\text{=}\text{H}_{\text{s}}$. The squared anchor Z-score is a non-negative association-evidence score whose magnitude depends on GWAS statistical power. It does not estimate per-signal heritability, causal effect size or the probability that the signal is causal. We interpret allocations and enrichment within each trait.

**Candidate gene scoring and regulatory evaluation**

**Candidate genes and mapping weights**

For each prepared SNP $\text{v}$, the candidate set $\text{G}_{\text{v}}$ included genes with a transcription start site (TSS) within 500 kb and additional same-chromosome genes supported by the activity-by-contact (ABC) annotation^24^. For duplicate SNP-gene ABC records, we kept the largest supplied ABC value. If the candidate set was empty, we used the nearest annotated TSS on the same chromosome. Let $\text{d}_{\text{vg}}$ be the absolute SNP-to-TSS distance in base pairs and $\text{A}_{\text{vg}}$ the ABC support feature, set to zero for pairs without ABC support. The core mapping implementation used the transformed distance $\text{D}_{\text{vg}}\text{=−}\text{d}_{\text{vg}}\text{/100,000}$.

The primary distance-plus-ABC (DA) model uses a fixed linear predictor

$$\text{η}_{\text{vg}}\text{=0.388357}\text{D}_{\text{vg}}\text{+0.990961}\text{A}_{\text{vg}}\text{.}$$

We used coefficients from the externally calibrated DA model for all traits. We applied a softmax to the linear scores within each SNP’s candidate set. Because the fitted logistic model’s intercept cancels in the normalization, the allocation is

$$\text{P}\left( \text{g}\text{∣}\text{v} \right)\text{=}\frac{\text{exp}\left( \text{η}_{\text{vg}} \right)}{\sum_{\text{h∈}\text{G}_{\text{v}}} \text{exp}\left( \text{η}_{\text{v}\text{h}} \right)}\text{, }\text{g}\text{∈}\text{G}_{\text{v}}\text{.}$$

Genes outside $\text{G}_{\text{v}}$ received zero weight. For each mapped SNP, $\text{P}\left( \text{g}\text{∣}\text{v} \right)$ sums to one and gives relative evidence shares. These are allocation weights, with no calibration as marginal probabilities of a regulatory effect. We retained the candidate-gene count and the effective gene count $\text{n}_{\text{eff}}\left( \text{v} \right)\text{=}\left[ \sum_{\text{g}\text{∈}\text{G}_{\text{v}}} \text{P}\left( \text{g}\text{∣}\text{v} \right)^{\text{2}} \right]^{\text{−1}}$ for LD-block matching.

**Evaluation against CRISPR perturbations**

We evaluated regulatory features using an external CRISPR benchmark^24^ comprising 3,716 regulatory-element-gene pairs (201 regulated and 3,515 unregulated). The labels capture detectable target-gene responses to perturbing the tested regulatory elements and do not identify effects of individually edited GWAS SNPs. We compared six feature combinations: distance alone (D), distance with ABC support (DA), distance with chromatin contact (DC), distance with ABC and chromatin contact (DAC), and GeneHancer-augmented models (DAG and DACG)^46^.

To prevent information leakage between overlapping regulatory loci, we grouped regulatory-element-gene pairs according to their genomic spans, defined by the intervals extending from each tested regulatory element to the transcription start site (TSS) of its target gene. Overlapping spans on the same chromosome were merged into connected components, with each component treated as a single locus group. This procedure yielded 161 locus groups, of which 90 contained at least one regulated pair.

Nested cross-validation was performed at the locus-group level, with five outer folds and four inner folds. Complete locus groups were assigned to folds using a greedy balancing procedure that prioritized the distribution of regulated pairs, total benchmark pairs and the number of locus groups across folds. The inner cross-validation was restricted to the corresponding outer training partition and was used to select the regularization parameter. Thus, pairs belonging to the same locus group were never distributed across training and validation partitions within either cross-validation stage.

We generated out-of-fold predictions from the held-out outer folds and evaluated predictive performance using the area under the receiver operating characteristic curve (AUROC) and average precision as the summary of the area under the precision-recall curve (AUPRC). We estimated 95% confidence intervals using 5,000 locus-group bootstrap replicates (seed = 20260928). In each replicate, 161 locus groups were sampled with replacement, retaining all regulatory-element-gene pairs within each sampled group. AUROC and average precision were recalculated from the fixed out-of-fold predictions for each feature combination. Identical locus-group resampling draws were used across feature combinations to enable paired comparisons. The models were not refitted during bootstrap resampling; therefore, the resulting confidence intervals quantify locus-level sampling uncertainty conditional on the fitted nested-cross-validation predictions.

The frozen DA model had an intercept of −1.279223 and a selected regularization parameter of zero. The benchmark evaluated the ranking of regulatory-element-gene pairs against experimental perturbation labels rather than calibrated causal gene probabilities. The resulting fixed DA rule was subsequently used to allocate genetic evidence among candidate genes for each SNP in the trait analyses.

For GeneHancer, we measured the fraction of distance-plus-ABC edges supported by GeneHancer and the fraction of SNPs for which adding GeneHancer evidence changed the top-ranked candidate gene. The primary spatial analyses used the DA model, whereas GeneHancer-augmented configurations were evaluated separately (Supplementary Tables S3-S5).

**Supplementary Note 2. Mathematical properties of conservation-constrained evidence routing**

**Signal-to-gene allocation**

The SNP-gene route receives the signal mass multiplied by the SNP weight and the conditional gene weight

$$\text{M}\left( \text{s}\text{,}\text{v}\text{,}\text{g} \right)\text{=}\text{H}_{\text{s}}\text{P}\left( \text{v}\text{∣}\text{s} \right)\text{P}\left( \text{g}\text{∣}\text{v} \right)\text{.}$$

Summation over SNPs within each association signal yields the signal-specific gene allocation

$$\text{P}\left( \text{g}\text{∣}\text{s} \right)\text{=}\sum_{\text{v}\text{∈}\text{V}_{\text{s}}} \text{P}\left( \text{v}\text{∣}\text{s} \right)\text{P}\left( \text{g}\text{∣}\text{v} \right)\text{,}$$

and the corresponding signal-gene evidence mass

$$\text{M}\left( \text{s}\text{,}\text{g} \right)\text{=}\text{H}_{\text{s}}\text{P}\left( \text{g}\text{∣}\text{s} \right)\text{.}$$

Summing over signals gives the total evidence for gene $\text{g}$ within a trait, $\text{M}_{\text{g}}\text{=}\sum_{\text{s}} \text{M}\left( \text{s}\text{,}\text{g} \right)$. When the graph covers all signal SNPs, both conditional allocations sum to one, so $\sum_{\text{g}} \text{M}\left( \text{s}\text{,}\text{g} \right)\text{=}\text{H}_{\text{s}}$ and $\sum_{\text{g}} \text{M}_{\text{g}}\text{=}\sum_{\text{s}} \text{H}_{\text{s}}$. Before spatial allocation, we verified that the graph covered the signal SNPs and that the resulting signal-to-gene distributions summed to one.

**Spatial allocation and path decomposition**

Given a gene-conditional spatial distribution $\text{P}\left( \text{a}\text{∣}\text{g} \right)$ from either backend, the total evidence carried by a signal-SNP-gene-annotation route is

$$\text{M}\left( \text{s}\text{,}\text{v}\text{,}\text{g}\text{,}\text{a} \right)\text{=}\text{H}_{\text{s}}\text{P}\left( \text{v}\text{∣}\text{s} \right)\text{P}\left( \text{g}\text{∣}\text{v} \right)\text{P}\left( \text{a}\text{∣}\text{g} \right)\text{.}$$

Marginalization gives the signal-specific spatial mass

$$\text{M}\left( \text{s}\text{,}\text{a} \right)\text{=}\sum_{\text{v}\text{,}\text{g}} \text{M}\left( \text{s}\text{,}\text{v}\text{,}\text{g}\text{,}\text{a} \right)\text{=}\text{H}_{\text{s}}\sum_{\text{g}} \text{P}\left( \text{g}\text{∣}\text{s} \right)\text{P}\left( \text{a}\text{∣}\text{g} \right)\text{,}$$

and the observed trait-level annotation mass

$$\text{M}_{\text{obs}}\left( \text{a} \right)\text{=}\sum_{\text{s}} \text{M}\left( \text{s}\text{,}\text{a} \right)\text{=}\sum_{\text{g}} \text{M}_{\text{g}}\text{P}\left( \text{a}\text{∣}\text{g} \right)\text{.}$$

For genes with observation-level profiles, the spot-level evidence is $\text{M}_{\text{obs}}\left( \text{i} \right)\text{=}\sum_{\text{g}} \text{M}_{\text{g}}\text{P}\left( \text{i}\text{∣}\text{g} \right)$, using the uniform background when appropriate. Masses add across disjoint annotations. With a complete, non-overlapping partition, the normalized weights imply

$$\sum_{\text{v}\text{,}\text{g}\text{,}\text{a}} \text{M}\left( \text{s}\text{,}\text{v}\text{,}\text{g}\text{,}\text{a} \right)\text{=}\text{H}_{\text{s}}\text{, }\sum_{\text{a}} \text{M}_{\text{obs}}\left( \text{a} \right)\text{=}\sum_{\text{s}} \text{H}_{\text{s}}\text{.}$$

The weights preserve total evidence while allowing it to be shared across alternative routes. Each route’s fraction describes relative allocation under the model and does not estimate an additive causal effect or an experimentally validated mediation probability. We reconstructed route masses from the stored signal, SNP-to-gene and gene-to-space weights and reported marginal and joint contributions separately. We audited conservation by comparing input mass with gene and spatial totals for individual signals and across signals and calculating absolute and relative discrepancies (Supplementary Tables S9 and S10).

**Conservation identity and route-specific contributions**

Let the distributions at all three allocation stages be non-negative and normalized on their corresponding domains. In particular, the candidate sets must cover every SNP with non-zero signal posterior weight, and the spatial annotation sets must form a complete, disjoint partition of the spatial reference. By interchanging the finite sums,

$$\sum_{\text{v}\text{,}\text{g}\text{,}\text{a}} \text{M}\left( \text{s}\text{,}\text{v}\text{,}\text{g}\text{,}\text{a} \right)\text{=}\text{H}_{\text{s}}\sum_{\text{v}} \text{P}\left( \text{v}\text{∣}\text{s} \right)\left[ \sum_{\text{g}} \text{P}\left( \text{g}\text{∣}\text{v} \right)\left( \sum_{\text{a}} \text{P}\left( \text{a}\text{∣}\text{g} \right) \right) \right]\text{=}\text{H}_{\text{s}}\text{.}$$

This identity holds for each signal regardless of the magnitude of its unnormalized scores. Summing over signals gives the trait-level identity. A gene allocates exactly its incoming mass across space, independently of the number of mapped genes or spatial observations.

A route’s fraction of the originating signal is

$$\frac{\text{M}\left( \text{s}\text{,}\text{v}\text{,}\text{g}\text{,}\text{a} \right)}{\text{H}_{\text{s}}}\text{=}\text{P}\left( \text{v}\text{∣}\text{s} \right)\text{P}\left( \text{g}\text{∣}\text{v} \right)\text{P}\left( \text{a}\text{∣}\text{g} \right)\text{,}$$

for $\text{H}_{\text{s}}\text{>0}$. A signal’s share of an annotation is $\text{M}\left( \text{s}\text{,}\text{a} \right)\text{/}\text{M}_{\text{obs}}\left( \text{a} \right)$ when the observed annotation mass is positive. For annotation $\text{a}$, a gene contributes $\text{M}_{\text{g}}\text{P}\left( \text{a}\text{∣}\text{g} \right)$, and dividing by $\text{M}_{\text{obs}}\left( \text{a} \right)$ gives the gene’s share of total annotation evidence. The route fraction is relative to the originating signal, while the signal and gene shares are relative to the annotation total. Visualisations of selected routes or destinations must include the remainder as a residual or explicitly use the displayed subtotal as their denominator.

Given input mass $\text{H}\text{>0}$ and output mass $\text{M}_{\text{out}}$, the absolute discrepancy is $\left| \text{M}_{\text{out}}\text{−}\text{H} \right|$ and the relative discrepancy is $\left| \text{M}_{\text{out}}\text{−}\text{H} \right|\text{/}\text{H}$. Both are zero in exact arithmetic under the stated conditions. Non-zero discrepancies may arise from finite-precision computation or incomplete mappings. This identity applies to the model-defined evidence mass. Biological correctness, allelic effects and mediation require separate evidence.

**Supplementary Note 3. Mathematical formulation of the gene-to-space kernels**

**SGK and GSS spatial allocations**

Let $\text{i}$ index the $\text{n}$ observations (cells or spots) in a section, with coordinates $\text{x}_{\text{i}}$ and biological annotation $\text{a}\left( \text{i} \right)$. The two backends produce non-negative spatial profiles for each gene independently of the GWAS. SGK is a deterministic soft multi-scale spatial gene kernel, and GSS is adapted from gsMap. Both backends use the same genetic front end, signal mass and inference procedure.

**Soft multi-scale spatial gene kernel (SGK)**

SGK uses local expression coherence to construct gene-conditional spatial profiles without fitting a graph neural network. We removed genes with no detected counts and selected up to 3,000 highly variable genes using the Seurat v3 criterion in Scanpy^47,48^. We normalized expression to 10,000 counts per observation and applied $\text{log}\left( \text{1+}\text{x} \right)$. For principal component analysis (PCA), we centred and scaled the highly variable genes to zero mean and unit variance, clipped the scaled values to the interval [−10, 10], and retained up to 300 components. We used the PCA representation for similarities between observations and the normalized log-expression matrix for gene-specific spatial profiles.

For each focal observation $\text{i}$, we found the spatial nearest neighbours at three sizes, $\text{k}\text{∈\{21,51,101\}}$, excluding the focal observation. Let $\text{N}_{\text{k}}\left( \text{i} \right)$ be the neighbours of $\text{i}$ at scale $\text{k}$, $\text{d}_{\text{ij}}\text{=∥}\text{x}_{\text{i}}\text{−}\text{x}_{\text{j}}\text{∥}_{\text{2}}$ the spatial distance, $\text{h}_{\text{i}}^{\left( \text{k} \right)}$ the distance to the $\text{k}$th neighbour and $\text{c}_{\text{ij}}$ the cosine similarity between the PCA representations of observations $\text{i}$ and $\text{j}$. The unnormalized affinity is the product of a spatial Gaussian kernel and an expression-similarity weight

$$\text{W}_{\text{ij}}^{\left( \text{k} \right)}\text{=exp​}\left[ \text{−}\frac{\text{d}_{\text{ij}}^{\text{2}}}{\text{2}\left( \text{h}_{\text{i}}^{\left( \text{k} \right)} \right)^{\text{2}}} \right]\text{exp​}\left[ \frac{\text{c}_{\text{ij}}\text{−1}}{\text{τ}_{\text{e}}} \right]\text{, }\text{j}\text{∈}\text{N}_{\text{k}}\left( \text{i} \right)\text{,}$$

Here, $\text{τ}_{\text{e}}\text{=0.10}$ is the expression-affinity temperature. The distance to the last selected neighbour sets a bandwidth that adapts to local spatial density. We replaced zero bandwidths with the median positive bandwidth and applied a positive numerical lower bound. We then normalized affinities within each focal neighbourhood, giving

$$\text{K}_{\text{ij}}^{\left( \text{k} \right)}\text{=}\frac{\text{W}_{\text{ij}}^{\left( \text{k} \right)}}{\sum_{\text{l}\text{∈}\text{N}_{\text{k}}\left( \text{i} \right)} \text{W}_{\text{il}}^{\left( \text{k} \right)}}\text{.}$$

Let $\text{X}_{\text{ig}}$ denote normalized log-expression of gene $\text{g}$ at observation $\text{i}$. The leave-self-out local smoothed expression at each scale was

$${\tilde{\text{X}}}_{\text{ig}}^{\left( \text{k} \right)}\text{=}\sum_{\text{j}\text{∈}\text{N}_{\text{k}}\left( \text{i} \right)} \text{K}_{\text{ij}}^{\left( \text{k} \right)}\text{X}_{\text{jg}}\text{.}$$

For each gene and scale, we calculated the Pearson correlation $\text{r}_{\text{gk}}$ between the observed and locally smoothed expression vectors across the section. A softmax of these correlations gives the gene-specific scale weights

$$\text{ω}_{\text{gk}}\text{=}\frac{\text{exp}\left( \text{r}_{\text{gk}}\text{/}\text{τ}_{\text{k}} \right)}{\sum_{\text{l}\text{∈\{21,51,101\}}} \text{exp}\left( \text{r}_{\text{gl}}\text{/}\text{τ}_{\text{k}} \right)}\text{, }\text{τ}_{\text{k}}\text{=0.05.}$$

The multi-scale smoothed profile and reliability coefficient were calculated as

$${\tilde{\text{X}}}_{\text{ig}}\text{=}\sum_{\text{k}} \text{ω}_{\text{gk}}{\tilde{\text{X}}}_{\text{ig}}^{\left( \text{k} \right)}\text{, }\text{ρ}_{\text{g}}\text{=}\sum_{\text{k}} \text{ω}_{\text{gk}}\text{max}\left( \text{0,}\text{r}_{\text{gk}} \right)\text{,}$$

We restricted the correlations and reliability coefficient to their valid ranges. Genes with more predictable local expression retain more of their informative profile, while profiles with low reliability shrink toward the spatially uniform background. To construct the informative profile, we kept positive enrichment relative to mean expression ${\overline{\text{X}}}_{\text{g}}\text{=}\text{n}^{\text{−1}}\sum_{\text{i}} \text{X}_{\text{ig}}$ across the section

$$\text{E}_{\text{ig}}\text{=max}\left( \text{0,}\frac{{\tilde{\text{X}}}_{\text{ig}}}{\text{max}\left( {\overline{\text{X}}}_{\text{g}}\text{,}\text{10}^{\text{−8}} \right)}\text{−1} \right)\text{.}$$

The informative profile is $\text{Q}\left( \text{i}\text{∣}\text{g} \right)\text{=}\text{E}_{\text{ig}}\text{/}\sum_{\text{j}} \text{E}_{\text{jg}}$ when the denominator is positive. The primary analysis used a profile power of one. If no observation had positive enrichment, we set $\text{Q}\left( \text{i}\text{∣}\text{g} \right)$ to $\text{1/}\text{n}$ and $\text{ρ}_{\text{g}}$ to zero. The final allocation shrinks the informative profile toward uniformity according to its reliability

$$\text{P}_{\text{SGK}}\left( \text{i}\text{∣}\text{g} \right)\text{=}\text{ρ}_{\text{g}}\text{Q}\left( \text{i}\text{∣}\text{g} \right)\text{+}\left( \text{1−}\text{ρ}_{\text{g}} \right)\frac{\text{1}}{\text{n}}\text{.}$$

We renormalized each gene’s weights to sum to one and summed the weights within each annotation, giving $\text{P}_{\text{SGK}}\left( \text{a}\text{∣}\text{g} \right)\text{=}\sum_{\text{i}\text{:}\text{a}\left( \text{i} \right)\text{=}\text{a}} \text{P}_{\text{SGK}}\left( \text{i}\text{∣}\text{g} \right)$. Differences in the overall magnitude of a gene’s spatial expression profile therefore do not change the amount of incoming evidence allocated for that gene.

**Gene spatial specificity (GSS)**

We used the gene spatial specificity module from gsMap (v1.73.7)^19^. Its graph neural network learns representations of spatial observations. It then uses neighbours with similar expression profiles to estimate local gene specificity, including the gene-rank-based score and expression-prevalence adjustment. We retained that scoring procedure and the original graph-model hyperparameters. The port used 3,000 input features and 300 principal components, with 101 spatial candidates from which it selected 21 neighbours. Implementation changes addressed compatibility, memory management and output format.

Let $\text{S}_{\text{gi}}^{\text{GSS}}$ be the non-negative GSS score for gene $\text{g}$ in observation $\text{i}$. For evidence routing, we normalized the scores over observations separately for each gene

$$\text{P}_{\text{GSS}}\left( \text{i}\text{∣}\text{g} \right)\text{=}\frac{\text{S}_{\text{gi}}^{\text{GSS}}}{\sum_{\text{j}\text{=1}}^{\text{n}} \text{S}_{\text{gj}}^{\text{GSS}}}\text{.}$$

For an annotation $\text{a}$, the gene-to-annotation allocation was calculated by summing the corresponding observation-level weights:

$$\text{P}_{\text{GSS}}\left( \text{a}\text{∣}\text{g} \right)\text{=}\frac{\sum_{\text{i}\text{:}\text{a}\left( \text{i} \right)\text{=}\text{a}} \text{S}_{\text{gi}}^{\text{GSS}}}{\sum_{\text{j}\text{=1}}^{\text{n}} \text{S}_{\text{gj}}^{\text{GSS}}}\text{.}$$

This gene-wise normalization adapts the original GSS scores for evidence routing in LCSR.

**Spatial background for unrepresented genes**

With either backend, a gene lacking an informative spatial profile retained its incoming evidence and received weights proportional to annotation size. With $\text{n}_{\text{a}}$ observations in annotation $\text{a}$, the background weight is $\text{P}_{\text{0}}\left( \text{a} \right)\text{=}\text{n}_{\text{a}}\text{/}\text{n}$. We checked that the allocation weights for each gene were non-negative and summed to one.

**Supplementary Note 4. Construction of the matched LD-block null and statistical inference**

**Genomic architecture and matched donor sampling**

The expected spatial allocation depends on the number and genomic organization of candidate SNPs and genes and on gene expression in the spatial reference. We used a trait-specific empirical null with matched LD blocks to estimate this background. Each prepared block $\text{b}$ is described by four architecture features

$$\text{f}_{\text{b}}\text{=}\left( \text{log}\left( \text{1+}\text{n}_{\text{b}} \right)\text{, log}\left( \text{1+}\text{ℓ}_{\text{b}} \right)\text{, log}\left( \text{1+}{\overline{\text{m}}}_{\text{b}} \right)\text{, log}\left( \text{1+}{\overline{\text{e}}}_{\text{b}} \right) \right)\text{,}$$

Here, $\text{n}_{\text{b}}$ is the number of prepared SNPs, $\text{ℓ}_{\text{b}}$ is the genomic span, ${\overline{\text{m}}}_{\text{b}}$ is the mean candidate-gene count per SNP and ${\overline{\text{e}}}_{\text{b}}$ is the mean effective gene count per SNP. We log1p-transformed the four features before standardization. For the primary trait-specific analyses, the across-block median and MAD were calculated using all blocks represented in that trait's complete prepared SNP universe, before identifying source blocks with retained signals or constructing donor pools. For component-wise analyses using a frozen block architecture, the median and MAD were calculated across all blocks in the supplied architecture. We subtracted the across-block median and divided by 1.4826 times the MAD. If the MAD-based scale was below 10⁻¹², we used the sample standard deviation (ddof = 1) as the alternative scale while retaining the median as the centring value. If the sample standard deviation was also below 10⁻¹², the procedure terminated with an error. We ranked donor blocks by Euclidean distance between the standardized feature vectors.

For each source block with $\text{J}_{\text{b}}$ retained signals, the donor pool consisted of the 50 nearest eligible blocks with at least $\text{J}_{\text{b}}$ prepared SNPs. We placed the source block last by assigning it an infinite self-distance. Other trait-associated blocks could enter the pool. Matching uses SNP and gene-mapping features and does not require equal LD correlation matrices. In each of 20,000 replicates, we drew one donor block uniformly from each source block’s pool, then sampled $\text{J}_{\text{b}}$ distinct SNPs uniformly without replacement from that block. We assigned one sampled SNP to each source signal and kept its original evidence mass $\text{H}_{\text{s}}$. The sampled SNPs acted as pseudo-causal carriers for the background calculation.

For a prepared SNP $\text{v}$, its spatial allocation profile was computed as

$$\text{P}\left( \text{a}\text{∣}\text{v} \right)\text{=}\sum_{\text{g}} \text{P}\left( \text{g}\text{∣}\text{v} \right)\text{P}\left( \text{a}\text{∣}\text{g} \right)\text{.}$$

Let $\text{v}_{\text{s}}^{\text{∗}\left( \text{r} \right)}$ be the pseudo-causal SNP assigned to signal $\text{s}$ in replicate $\text{r}$. The null evidence mass at annotation $\text{a}$ was calculated as

$$\text{M}_{\text{null}}^{\left( \text{r} \right)}\left( \text{a} \right)\text{=}\sum_{\text{s}} \text{H}_{\text{s}}\text{P}\left( \text{a}\text{∣}\text{v}_{\text{s}}^{\text{∗}\left( \text{r} \right)} \right)\text{.}$$

Across replicates, the number of signals per source block and the total trait evidence remained fixed. Only the sites carrying the evidence changed. Each resampled signal used a single SNP as its carrier, and we reused the original SuSiE-RSS fits throughout. The resulting test asks whether enrichment exceeds that expected under this matched architecture and resampling scheme, conditional on the observed GWAS signals. The primary analysis used pools of 50 blocks and 20,000 replicates.

**Annotation-level inference**

For each trait and annotation, we computed a one-sided empirical *P* value as the upper-tail probability under the matched null, with a plus-one correction

$$\text{P}_{\text{emp}}\left( \text{a} \right)\text{=}\frac{\text{1+}\sum_{\text{r}\text{=1}}^{\text{R}} \text{1}\text{\{}\text{M}_{\text{null}}^{\left( \text{r} \right)}\left( \text{a} \right)\text{≥}\text{M}_{\text{obs}}\left( \text{a} \right)\text{\}}}{\text{R}\text{+1}}\text{, }\text{R}\text{=20,000.}$$

We also calculated the expected evidence mass and the observed-to-expected enrichment ratio:

$${\overline{\text{M}}}_{\text{null}}\left( \text{a} \right)\text{=}\frac{\text{1}}{\text{R}}\sum_{\text{r}\text{=1}}^{\text{R}} \text{M}_{\text{null}}^{\left( \text{r} \right)}\left( \text{a} \right)\text{, O/E}\left( \text{a} \right)\text{=}\frac{\text{M}_{\text{obs}}\left( \text{a} \right)}{{\overline{\text{M}}}_{\text{null}}\left( \text{a} \right)}\text{.}$$

We reported O/E only for positive expected mass. A ratio above one means more evidence was allocated to the annotation than expected under the matched null. This enrichment ratio does not estimate heritability or an odds ratio. We adjusted empirical *P* values across tested annotations within each trait and reference using the Benjamini-Hochberg procedure^49^. For brain analyses, we adjusted separately within each section and annotation level. We called adjusted *P* values below 0.05 significant. The cross-method benchmark used separate leave-one-trait-out calibration.

**Matching and resampling formulation**

Writing $\text{f}_{\text{bj}}$ for feature $\text{j}$ of block $\text{b}$, the standardized feature is $\text{z}_{\text{bj}}\text{=}\left( \text{f}_{\text{bj}}\text{−}\text{m}_{\text{j}} \right)\text{/}\text{s}_{\text{j}}$, where $\text{m}_{\text{j}}\text{=}\text{median}_{\text{b}}\text{f}_{\text{bj}}$ and $\text{s}_{\text{j}}\text{=1.4826}\text{median}_{\text{b}}\left| \text{f}_{\text{bj}}\text{−}\text{m}_{\text{j}} \right|$ (the sample standard deviation, calculated with ddof = 1, was used when the MAD-based scale was below 10⁻¹²; if the sample standard deviation was also below 10⁻¹², the analysis terminated with an error). The distance used for donor ranking is

$$\text{D}\left( \text{b}\text{,}\text{b}\text{′} \right)\text{=}\left[ \sum_{\text{j}\text{=1}}^{\text{4}} \left( \text{z}_{\text{bj}}\text{−}\text{z}_{\text{b}\text{′}\text{j}} \right)^{\text{2}} \right]^{\text{1/2}}\text{.}$$

Let $\text{D}_{\text{b}}$ be the matched donor pool and $\text{V}_{\text{b}\text{′}}$ the prepared SNP set in donor block $\text{b}\text{′}$. For replicate $\text{r}$, the source block’s donor is sampled uniformly from $\text{D}_{\text{b}}$, and an ordered sample of $\text{J}_{\text{b}}$ distinct SNPs from $\text{V}_{\text{b}\text{′}}$ is assigned to its $\text{J}_{\text{b}}$ source signals. Because $\sum_{\text{a}} \text{P}\left( \text{a}\text{∣}\text{v} \right)\text{=1}$ for every eligible carrier, the resulting total null mass satisfies

$$\sum_{\text{a}} \text{M}_{\text{null}}^{\left( \text{r} \right)}\left( \text{a} \right)\text{=}\sum_{\text{s}} \text{H}_{\text{s}}$$

in every replicate if the annotations form a complete partition. Resampling changes how the fixed total mass is distributed across annotations. The null is conditional on the trait’s prepared SNP set, mapping graph, selected source blocks and signal masses.

**Supplementary Note 5. Benchmark calibration and statistical evaluation**

**Reference labels, cross-method comparison and sensitivity analysis**

**Representative traits and biological reference labels**

We used the same embryonic reference to examine tissue allocation for IQ, mean corpuscular haemoglobin concentration (MCHC) and height. Before comparing methods, we grouped the 25 tissue annotations by biological relevance. Core positive tissues were expected primary or direct anatomical contexts. Related/ambiguous tissues were potential secondary, systemic or developmental contexts whose direct involvement was uncertain. Strict negative tissues were considered unlikely primary targets under the reference definition. Supplementary Tables S7 and S17 give the labels and rationales. The categories describe anatomical expectations. The labels establish neither tissue causality nor a statistical null.

We compared LCSR-SGK and LCSR-GSS with native gsMap^19^ using the same trait and spatial reference. Native gsMap uses GSS-based SNP annotations, spatial stratified LD score regression and Cauchy combination of spatial associations. Two hybrid configurations are detailed below (Supplementary Tables S6-S8). For representative traits, we counted annotations with a method-specific adjusted *P* value below 0.05. The comparison was descriptive because the statistical models have different operating characteristics.

**Component-wise benchmarking of spatial allocation and genetic evidence routing**

We constructed two hybrid configurations to examine the contributions of spatial allocation and genetic evidence routing separately from their respective inference frameworks. Both used the same embryonic spatial reference as the primary tissue benchmark.

**gsMap with SGK-based spatial allocation (gsMap-SGK)**

We retained the native gsMap marker-score total of each gene and redistributed it across observations using the SGK allocation described in Supplementary Note 3. Let $\text{S}_{\text{gi}}^{\text{GSS}}$ denote the original GSS marker score of gene $\text{g}$ in observation $\text{i}$, and let $\text{K}_{\text{gi}}$ denote its non-negative SGK weight. For a section containing $\text{n}$ observations, the total native marker score is

$$\text{C}_{\text{g}}\text{=}\sum_{\text{i}\text{=1}}^{\text{n}} \text{S}_{\text{gi}}^{\text{GSS}}\text{.}$$

We aligned the gene and observation axes of the GSS and SGK matrices and normalized the SGK weights separately for each gene. When the sum of SGK weights was positive, the allocation was

$$\text{P}_{\text{SGK}}\text{(}\text{i}\text{∣}\text{g}\text{)=}\frac{\text{K}_{\text{gi}}}{\sum_{\text{j}\text{=1}}^{\text{n}} \text{K}_{\text{gj}}}\text{.}$$

For a gene with zero total SGK weight, we set $\text{P}_{\text{SGK}}\text{(i∣g)}$ to $\frac{\text{1}}{\text{n}}$. The modified marker score was

$${\text{S}\text{̃}}_{\text{gi}}\text{=}\text{C}_{\text{g}}\text{P}_{\text{SGK}}\text{(}\text{i}\text{∣}\text{g}\text{).}$$

Since the SGK weights sum to one across observations, the modified scores satisfy

$$\sum_{\text{i}\text{=1}}^{\text{n}} {\text{S}\text{̃}}_{\text{gi}}\text{=}\text{C}_{\text{g}}\text{=}\sum_{\text{i}\text{=1}}^{\text{n}} \text{S}_{\text{gi}}^{\text{GSS}}\text{.}$$

Thus, SGK changes the spatial distribution of each gene’s marker scores while retaining its native GSS total. The modified marker-score matrix was used to construct spatial LD scores with the gsMap procedure, followed by spatial stratified LD score regression and Cauchy combination. Tissue-level P values were adjusted across the 25 annotations within each trait by the Benjamini-Hochberg procedure. Retaining each gene’s marker-score total does not imply conservation of GWAS-derived genetic evidence across mapping layers.

**gsMap spatial annotations with LCSR empirical inference**

In this configuration, the official gsMap v1.73.7 quick-mode spatial annotation scores replaced the conservation-constrained SNP-to-annotation profiles of LCSR. We retained the LCSR genetic signal representation, within-signal SNP posterior weights, signal evidence masses and matched LD-block inference procedure. Let $\text{W}_{\text{vg}}$ denote the native gsMap SNP-gene LD-score weight for variant $\text{v}$ and gene $\text{g}$. We summed raw GSS marker scores over observations belonging to annotation $\text{a}$, giving

$$\text{A}_{\text{va}}^{\text{gsMap}}\text{=}\sum_{\text{g}} \text{W}_{\text{vg}}\sum_{\text{i}\text{:}\text{a}_{\text{i}}\text{=}\text{a}} \text{S}_{\text{gi}}^{\text{GSS}}\text{.}$$

By linearity, summing marker scores within annotations before matrix multiplication is equivalent to summing the corresponding spot-level gsMap annotation scores. Neither SNP-to-gene probability normalization nor gene-wise spatial normalization was applied. We retained negative LD-score-derived values and did not normalize the SNP-to-annotation rows or rescale them across annotations. SNPs absent from the gsMap weight matrix received zero annotation profiles to preserve the LCSR SNP index. These raw scores are not conditional allocation probabilities.

Using the signal masses $\text{H}_{\text{s}}$ and posterior weights $\text{P(v∣s)}$ defined in Supplementary Note 1, we calculated the observed trait-level annotation score as a signal-mass-weighted average:

$$\text{T}_{\text{a}}^{\text{obs}}\text{=}\frac{\text{1}}{\text{H}_{\text{total}}}\sum_{\text{s}} \text{H}_{\text{s}}\sum_{\text{v}} \text{P}\text{(}\text{v}\text{∣}\text{s}\text{)}\text{A}_{\text{va}}^{\text{gsMap}}\text{, }\text{ }\text{H}_{\text{total}}\text{=}\sum_{\text{s}} \text{H}_{\text{s}}\text{.}$$

For the empirical null, we retained the four LCSR block-matching features and donor sampling procedure described in Supplementary Note 4. For each source block, one donor was sampled from the 50 nearest eligible blocks and distinct pseudo-causal SNPs were drawn without replacement. Each sampled SNP carried the original evidence mass of its assigned signal. Let $\text{v}_{\text{s}}^{\text{∗(r)}}$ denote the pseudo-causal SNP for signal $\text{s}$ in replicate $\text{r}$. The corresponding null score was

$$\text{T}_{\text{a}}^{\text{(}\text{r}\text{)}}\text{=}\frac{\text{1}}{\text{H}_{\text{total}}}\sum_{\text{s}} \text{H}_{\text{s}}\text{A}_{\text{v}_{\text{s}}^{\text{∗(}\text{r}\text{)}}\text{,}\text{a}}^{\text{gsMap}}\text{.}$$

This resampling preserves the number of signals per source block and their input evidence masses, but the sum of annotation scores is not constrained to equal the input mass or to remain constant across replicates.

Across $\text{R}$ = 20,000 null replicates, the matched-null mean and the observed-to-expected ratio were

$$\overline{\text{T}_{\text{a}}^{\text{null}}}\text{=}\frac{\text{1}}{\text{R}}\sum_{\text{r}\text{=1}}^{\text{R}} \text{T}_{\text{a}}^{\text{(}\text{r}\text{)}}\text{, }\text{O/E}_{\text{a}}\text{=}\frac{\text{T}_{\text{a}}^{\text{obs}}}{\overline{\text{T}_{\text{a}}^{\text{null}}}}\text{.}$$

O/E is interpreted as a score enrichment ratio when the expected score is positive. We calculated the upper-tail empirical P value with a plus-one correction:

$$\text{P}_{\text{a}}\text{=}\frac{\text{1+}\sum_{\text{r}\text{=1}}^{\text{R}} \text{1\{}\text{T}_{\text{a}}^{\text{(}\text{r}\text{)}}\text{≥}\text{T}_{\text{a}}^{\text{obs}}\text{\}}}{\text{R}\text{+1}}\text{.}$$

We adjusted the empirical P values across the 25 annotations within each trait using the Benjamini-Hochberg procedure. The observed statistic and matched-null mean are signal-weighted gsMap annotation scores, not conserved genetic evidence masses. O/E describes enrichment relative to the matched background and is not an evidence allocation fraction. Absolute scores should not be compared directly with the genetic evidence masses of LCSR-GSS or LCSR-SGK. For the spatial maps, we retained the native gsMap spot-level association P values; empirical inference in this hybrid was performed at the annotation level only (Supplementary Table S6).

**Leave-one-trait-out matched false-positive-rate analysis**

We compared nominal annotation-level *P* values from LCSR-SGK, LCSR-GSS and gsMap for 77 paired GWAS on the same trait-tissue grid. For method $\text{m}$, trait $\text{t}$ and annotation $\text{a}$, the score was $\text{S}_{\text{mta}}\text{=−}\text{log}_{\text{10}}\left( \text{P}_{\text{mta}} \right)$. For each method and held-out trait, we estimated the threshold from strict negative annotation scores in the other 76 traits. Related/ambiguous scores were excluded. Let $\text{N}$ be the number of strict negative training scores, ordered as $\text{S}_{\left( \text{1} \right)}\text{≥⋯≥}\text{S}_{\left( \text{N} \right)}$. With target error rate $\text{γ}\text{=0.05}$ and $\text{k}\text{=⌊}\text{γN}\text{⌋}$, the boundary was $\text{B}\text{=}\text{S}_{\left( \text{k}\text{+1} \right)}$. We called a held-out annotation positive only if $\text{S}_{\text{mta}}\text{>}\text{B}$, leaving ties uncalled. The threshold used nominal *P* values without prior BH adjustment.

For trait $\text{t}$, let $\text{C}_{\text{t}}$ and $\text{N}_{\text{t}}$ be the numbers of core positive and strict negative annotations, respectively, and let $\text{T}\text{P}_{\text{t}}$ and $\text{F}\text{P}_{\text{t}}$ be the corresponding numbers called positive. The empirical reference-based false-positive rate and core tissue recovery were calculated as

$$\text{FPR}_{\text{t}}\text{=}\frac{\text{F}\text{P}_{\text{t}}}{\text{N}_{\text{t}}}\text{, }\text{Recall}_{\text{t}}\text{=}\frac{\text{T}\text{P}_{\text{t}}}{\text{C}_{\text{t}}}\text{.}$$

We defined recall only for traits with at least one core positive tissue. The macro estimate weighted eligible traits equally. The pooled estimate summed counts across traits. The core recovery analysis included 58 traits and 69 core positive trait-tissue pairs. We resampled traits with replacement to obtain 95% percentile bootstrap confidence intervals (10,000 replicates). We compared the methods using two-sided paired Wilcoxon signed-rank tests with Holm adjustment across the three contrasts^50^. These metrics measure concordance with the curated tissue labels. Biological sensitivity and formal type I error would require different reference definitions. GWAS can share participants or genetic architecture, so resampling traits does not yield independent biological replication.

**Graded relevance sensitivity analysis**

To assess sensitivity to binary biological reference definitions, we assigned a partial relevance weight $\text{w}$ to related/ambiguous tissues, while retaining unit weight for core positive tissues and zero weight for strict negative tissues. If $\text{A}_{\text{t}}$ denotes the number of related/ambiguous tissues and $\text{A}_{\text{t}}^{\text{hit}}$ the number called positive, graded recall was defined as

$$\text{Recall}_{\text{t}}\left( \text{w} \right)\text{=}\frac{\text{T}\text{P}_{\text{t}}\text{+}\text{w}\text{A}_{\text{t}}^{\text{hit}}}{\text{C}_{\text{t}}\text{+}\text{w}\text{A}_{\text{t}}}\text{.}$$

We evaluated $\text{w}\text{∈\{0.25,0.50,0.75\}}$ using the original held-out calls and thresholds. Only the definition of recovery changed. Traits with a positive weighted denominator entered the macro-average, allowing all 77 traits to be evaluated. We obtained confidence intervals by resampling traits (Supplementary Table S20).

**Supplementary Note 6. Conservation-ablation models and representative genetic routes**

**Removal of local normalization constraints**

We compared four GSS-based routing configurations with the input signals, signal masses and candidate mapping graph held fixed. The full model normalized both SNP-to-gene and gene-to-space scores. The three ablations removed SNP-to-gene normalization only, gene-to-space normalization only, or both. Let $\text{W}_{\text{vg}}$ denote the stored non-negative SNP-to-gene score before normalization and $\text{U}_{\text{ga}}$ the raw GSS score summed across observations in annotation $\text{a}$. The full model normalizes these scores across candidate genes and spatial annotations, respectively. An ablation replaces the relevant conditional weight with its raw score. With edge weights $\text{T}_{\text{vg}}$ and $\text{B}_{\text{ga}}$, the general model is

$$\text{M}^{\text{model}}\left( \text{s}\text{,}\text{a} \right)\text{=}\text{H}_{\text{s}}\sum_{\text{v}} \sum_{\text{g}} \text{P}\left( \text{v}\text{∣}\text{s} \right)\text{T}_{\text{vg}}\text{B}_{\text{ga}}\text{,}$$

where $\text{T}_{\text{vg}}$ is $\text{P}\left( \text{g}\text{∣}\text{v} \right)$ or $\text{W}_{\text{vg}}$ and $\text{B}_{\text{ga}}$ is $\text{P}\left( \text{a}\text{∣}\text{g} \right)$ or $\text{U}_{\text{ga}}$, depending on the ablation. Genes without a positive GSS profile received the same annotation-size background in every configuration.

Removing a normalization step can change both the total spatial mass and how it is distributed. We recorded absolute mass and its ratio to the input, then used fractions of each model’s own total to compare allocation. For relevance class $\text{c}$ with annotation set $\text{A}_{\text{c}}$, the fraction for trait $\text{t}$ is

$$\text{F}_{\text{t}\text{,}\text{c}}^{\text{model}}\text{=}\frac{\sum_{\text{s}} \sum_{\text{a}\text{∈}\text{A}_{\text{c}}} \text{M}^{\text{model}}\left( \text{s}\text{,}\text{a} \right)}{\sum_{\text{s}} \sum_{\text{a}} \text{M}^{\text{model}}\left( \text{s}\text{,}\text{a} \right)}\text{.}$$

We used the signal-specific spatial total as the denominator for the corresponding signal-level fractions. Across the 77 GWAS, we calculated the paired full-minus-double-ablation change in each class fraction in percentage points, $\text{100}\left( \text{F}_{\text{t}\text{,}\text{c}}^{\text{full}}\text{−}\text{F}_{\text{t}\text{,}\text{c}}^{\text{double}} \right)$. We evaluated the differences using two-sided paired Wilcoxon signed-rank tests with Holm correction across the three relevance classes. We retained trait-level fractions, absolute masses and class compositions (Supplementary Tables S11-S13 and S21-S23).

To illustrate paths underlying the redistribution, we scored each signal by subtracting its strict negative evidence fraction from its core positive fraction. We ranked signals by how much that score increased in the full model relative to double ablation. We first considered signals whose core positive fraction did not decrease and whose strict negative fraction did not increase. If none met both criteria, we selected the signal with the largest score increase. These examples illustrate the redistribution among paths. They do not provide independent performance estimates. We used the original upstream and spatial weights to reconstruct signal-SNP-gene-tissue contributions and grouped the remaining contributions in residual categories where needed for display.

**Supplementary Note 7. Known-truth simulation and abundance perturbation**

**Synthetic causal paths and target recovery**

We simulated 40 prespecified causal SNP-gene-tissue paths across 30 distinct blocks with real European-ancestry LD structure and 25 simulated tissue annotations. Ten blocks contained one proximal path (S1), ten contained one distal path (S2) and ten contained two paths (S3). The simulated GWAS and eQTL sample sizes were 100,000 and 6,000, respectively. With effect vector $\text{β}$ and signed LD matrix $\text{R}$, we generated block-level GWAS statistics as $\text{z=}\sqrt{\text{N}}\text{Rβ+ε}$, with $\text{ε∼}\text{N}\left( \text{0,R} \right)$. We set the causal paths before mapping and added competing eQTL and expression signals. Downstream prediction used the simulated evidence and candidate gene weights, with the true paths reserved for evaluation.

We compared local normalization, which conserves each gene’s evidence, with global-only normalization, which conserves the total. Let $\text{w}_{\text{g}}$ be the fixed gene evidence fraction within a block, $\text{A}_{\text{ga}}$ the non-negative synthetic gene-tissue assay score and $\text{R}_{\text{g}}\text{=}\sum_{\text{a}} \text{A}_{\text{ga}}$ its gene-wise total. For genes with positive totals, the conditional spatial profile is $\text{Q}_{\text{ga}}\text{=}\text{A}_{\text{ga}}\text{/}\text{R}_{\text{g}}$. The local and global-only gene-tissue evidence fractions are

$$\text{F}_{\text{ga}}^{\text{local}}\text{=}\text{w}_{\text{g}}\text{Q}_{\text{ga}}\text{, }\text{F}_{\text{ga}}^{\text{global}}\text{=}\frac{\text{w}_{\text{g}}\text{A}_{\text{ga}}}{\sum_{\text{h}} \text{w}_{\text{h}}\text{R}_{\text{h}}}\text{.}$$

To vary overall expression while preserving each gene’s relative tissue profile, we multiplied all its tissue scores by an independent log-normal factor $\text{u}_{\text{g}}\text{=exp}\left( \text{1.5}\text{ϵ}_{\text{g}} \right)$, where $\text{ϵ}_{\text{g}}\text{∼}\text{N}\left( \text{0,1} \right)$. The underlying assay and gene evidence were the same in all conditions. The perturbed global-only fraction is

$$\text{F}_{\text{ga}}^{\text{global,pert}}\text{=}\frac{\text{w}_{\text{g}}\text{u}_{\text{g}}\text{A}_{\text{ga}}}{\sum_{\text{h}} \text{w}_{\text{h}}\text{u}_{\text{h}}\text{R}_{\text{h}}}\text{.}$$

Local normalization cancels the multiplier exactly because $\text{u}_{\text{g}}\text{A}_{\text{ga}}\text{/}\sum_{\text{b}} \text{u}_{\text{g}}\text{A}_{\text{gb}}\text{=}\text{Q}_{\text{ga}}$. All three conditions have unit total evidence fraction and use the same fine-mapping posterior weights. For global-only visualizations, we reweighted the displayed upstream contributions by the same gene-wise multiplier used downstream to balance the displayed flow. The underlying SNP posterior weights were kept fixed.

We generated twenty independent nuisance realizations per block and used the same draw in the local and perturbed global conditions. We ranked all candidate gene-tissue pairs by allocated evidence and counted recovery if all true pairs were among the top $\text{K}$, with $\text{K}$ equal to the number of prespecified causal pairs. We also calculated the evidence assigned to exact causal routes and to individual causal nodes. We averaged recovery within each block and compared conditions by paired, scenario-stratified bootstrap resampling of the 30 blocks (10,000 replicates, simulation seed 20261102). The block was the independent resampling unit. We selected the single-locus example after the simulations to illustrate sensitivity to gene abundance. The 30-block analysis evaluated recovery systematically (Supplementary Fig. S4 and Supplementary Tables S14 and S15).

**Supplementary Note 8. Brain-wide analysis and molecular-genetic follow-up**

**Brain-wide spatial enrichment and between-mouse consistency**

We applied LCSR to eight psychiatric and neurobehavioral traits (BIP, MDD, SCZ, SUD, AN, PTSD, ANX and SA) in the embryonic reference and the whole-mouse-brain spatial atlas^25,26^. For the brain atlas, we constructed SGK profiles from the coordinates and expression in each section and reused each trait’s target-independent signal-to-gene evidence. We computed annotation-level mass, matched-null enrichment and empirical *P* values separately for brain regions and cell subclasses. We applied BH correction within each trait, section and annotation level. Missing or untested annotations were kept distinct from tested annotations that did not reach significance.

We counted sections in which each annotation passed a within-section FDR threshold of 0.05. For comparison between mice, we averaged valid $\text{log}_{\text{2}}\left( \text{O/E} \right)$ values for each annotation separately within each mouse. We used Spearman correlations across annotations shared by Mouse1 and Mouse2 (19 cell subclasses and 24 brain regions). We projected the same human GWAS onto both animals, and sections within each animal were spatially related. The counts and correlations therefore describe within-atlas consistency. They do not measure independent GWAS or biological replication or establish a whole-brain FDR (Supplementary Tables S24-S29).

**Cell-subclass-specific evidence decomposition**

To identify genes contributing evidence to repeatedly implicated cell populations, we decomposed the signal-to-space evidence into gene-specific contributions. We applied the same selection criterion across all traits, retaining cell subclasses that showed significant enrichment in at least two sections across the two mice. For MDD, the five selected neuronal subclasses were olfactory bulb excitatory neurons, telencephalon excitatory neurons, telencephalon inhibitory neurons, olfactory bulb inhibitory neurons and dentate gyrus granule neurons.

For target subclass $\text{c}$, let $\text{P}_{\text{j}}\left( \text{c}\text{∣}\text{g} \right)$ denote the section-specific allocation for gene $\text{g}$. We averaged the weights over sections representing that subclass within each mouse and then gave each mouse equal weight, yielding $\text{P}_{\text{WB}}\left( \text{c}\text{∣}\text{g} \right)$. This prevents differences in section count from weighting one animal more heavily. The target-specific gene mass is

$$\text{M}_{\text{WB}}\left( \text{g}\text{,}\text{c} \right)\text{=}\sum_{\text{s}} \text{M}\left( \text{s}\text{,}\text{g} \right)\text{P}_{\text{WB}}\left( \text{c}\text{∣}\text{g} \right)\text{.}$$

For each selected subclass, we retained the ten genes with the largest target-specific mass. Shared genes were those in every subclass’s top ten. To display their section-resolved allocation, we excluded unannotated categories and renormalized the remaining biological subclass weights within each gene and section. For the Sankey plots of the five MDD targets, incoming gene mass included only the share routed to those targets in the common set of sections. An absent target contributed a structural zero. The displayed flows balance within that subset. Supplementary Tables S30 and S31 retain the complete signal, SNP, gene and cell contributions.

**Cell-type-specific cis-eQTL analysis**

We evaluated genes prioritized by LCSR for MDD, SA and SCZ using human brain cell-type-specific cis-expression quantitative trait locus (cis-eQTL) summary statistics from SingleBrain^51^. SingleBrain combines four cohorts with a reported total of 983 individuals of European ancestry. We considered seven major cell types: astrocytes, endothelial cells, excitatory neurons, inhibitory neurons, microglia, oligodendrocytes and oligodendrocyte precursor cells. The separately supplied MiGA3 microglial dataset was included as an additional analysis label within microglia. We paired gene-level cis-eQTL statistics standardized to GRCh38 with the disease GWAS to assess candidates from the mouse spatial reference using human genetic data.

Exposure and outcome data were intersected by rsID, with effect alleles aligned to a common orientation. Strand complements were permitted; ambiguous palindromic variants were removed when allele frequencies did not resolve their orientation. Coordinates were checked against the GRCh38 reference, and variants with invalid or incompatible statistics were excluded. The eQTL sample size was obtained from the input data when available, with 983 used as the resource-level fallback. For case-control GWAS, sample sizes and case fractions were derived from the corresponding study’s case and control counts.

**Mendelian randomization**

For each gene-cell type pair, cis-eQTL instruments required $\text{P}\text{<5×}\text{10}^{\text{−8}}$ and $\text{F}\text{=}\left( {\hat{\text{β}}}_{\text{X}}\text{/}\text{SE}_{\text{X}} \right)^{\text{2}}\text{>10}$. We clumped eligible variants in PLINK^52^ using the European-ancestry GRCh38 LD reference, an $\text{r}^{\text{2}}$ threshold of 0.001 and a 10 Mb window. The resulting independent instruments estimated the association between genetically proxied expression and the outcome^27,53^.

For a single instrument, the primary estimate was the Wald ratio $\hat{\text{θ}}\text{=}{\hat{\text{β}}}_{\text{Y}}\text{/}{\hat{\text{β}}}_{\text{X}}$ with standard error $\text{SE}_{\text{Y}}\text{/}\left| {\hat{\text{β}}}_{\text{X}} \right|$. With at least two instruments, we used inverse-variance weighted (IVW) estimation. For instrument $\text{j}$, let ${\hat{\text{θ}}}_{\text{j}}\text{=}{\hat{\text{β}}}_{\text{Yj}}\text{/}{\hat{\text{β}}}_{\text{Xj}}$ and $\text{w}_{\text{j}}\text{=}{\hat{\text{β}}}_{\text{Xj}}^{\text{2}}\text{/}\text{SE}_{\text{Yj}}^{\text{2}}$. Then

$${\hat{\text{θ}}}_{\text{IVW}}\text{=}\frac{\sum_{\text{j}} \text{w}_{\text{j}}{\hat{\text{θ}}}_{\text{j}}}{\sum_{\text{j}} \text{w}_{\text{j}}}\text{, SE}\left( {\hat{\text{θ}}}_{\text{IVW}} \right)\text{=}\left( \sum_{\text{j}} \text{w}_{\text{j}} \right)^{\text{−1/2}}\text{.}$$

We calculated two-sided normal-theory *P* values from the primary Wald or IVW estimate and its standard error. For IVW estimates, we used Cochran’s Q to assess heterogeneity. We also calculated MR-Egger and weighted-median estimates when at least three instruments were available. For each trait, we applied BH correction across successful primary gene-cell tests and separately within each cell type. Supplementary Table S33 reports FDR values from the within-cell-type correction. For binary outcomes, we exponentiated log-odds estimates and their 95% confidence intervals for the forest plots. We recorded pairs without eligible instruments as unavailable MR estimates (Supplementary Table S32).

**Approximate Bayes factor colocalization**

For each gene-cell type-trait combination, we ran approximate Bayes factor colocalization (coloc.abf)^28^ on the complete harmonized cis-region overlap, including variants outside the clumped MR set. We required at least 20 shared variants with finite effect estimates, positive standard errors and valid reference minor allele frequencies. We modeled the eQTL as quantitative and the disease GWAS as case-control, using the corresponding case fraction. The primary priors were $\text{p}_{\text{1}}\text{=}\text{10}^{\text{−4}}$ for association with expression, $\text{p}_{\text{2}}\text{=}\text{10}^{\text{−4}}$ for disease and $\text{p}_{\text{12}}\text{=}\text{10}^{\text{−5}}$ for both traits.

We recorded posterior probabilities for five regional hypotheses: no association with either trait (H0), association with expression alone (H1), association with disease alone (H2), association with both traits through distinct causal variants (H3) and association through one shared causal variant (H4). The dot plots show PP.H4 under the primary prior. Colocalisation was evaluated independently of MR, so a pair could have colocalization evidence even without eligible instruments. ABF assumes at most one causal variant per trait in the region. We interpreted MR and colocalization together to prioritise candidate gene-cell type pairs. Expression mediation and a causal role for the inferred location require additional evidence.

**Statistical reporting and reproducibility**

We checked evidence allocation for normalization and completeness at each mapping step and recorded failed blocks and missing estimates. We resampled within matched donor blocks while preserving the original signal masses and counts per source block. Method comparisons used the same biological relevance labels and paired GWAS wherever applicable. We resampled locus groups for the regulatory benchmark, independent LD blocks for the simulated recovery analysis and GWAS traits for the matched-FPR comparison. Each analysis applied its own statistical comparisons and multiple-testing corrections. Sections from the same animal and perturbations in the same simulated block do not count as independent replicates.

The GWAS and spatial data sources are summarized in Supplementary Tables S1 and S2. The primary numerical outputs, biological relevance classifications, evidence decompositions and molecular-genetic follow-up results are reported in Supplementary Tables S3-S33.
